# The impact of health system strengthening on all-cause mortality: a nine-year prospective cohort study with cost-effectiveness analysis in rural Madagascar

**DOI:** 10.64898/2026.12.14.26370448

**Authors:** Fabian Reitzug, Andres Garchitorena, Hobisoa L. Razanadranaivo, Luc Rakotonirina, Sarah-Anne Barriault, Benedicte Razafinjato, Jacques Aubin Kotchofa, Rafenoarimalala Hanitriniaina, Rado J. L. Rakotonanahary, Felana A. Ihantamalala, Michelle V. Evans, Andoniaina Tojoharimanda Tolojananahary, Vero Ramanandraitsiory, Andriatiana Tsitinomen’nyaina, Fiainamirindra Anjaratiana Ralaivavikoa, Estelle M. Raza-Fanomezanjanahary, Marius Randriamanambintsoa, Samuel Andrianambinina, Charlotte L. Z. Fraiberg, Laura F. Cordier, Karen E. Finnegan, Ando H. G. Randrianandrasana, Diana Ratsiambakaina, Ann C. Miller, Matthew H. Bonds

## Abstract

**Background:** Few studies have measured the population-level mortality impact and cost-effectiveness of health system strengthening (HSS) in sub-Saharan Africa, because whole-system interventions are complex and difficult to evaluate rigorously. We assessed the survival benefit and cost-effectiveness of a 9-year public-sector HSS intervention in rural Madagascar.

**Methods:** From 2014 to 2023, a partnership between the Ministry of Public Health (MoPH) and a non-governmental organisation (NGO) strengthened all six WHO building blocks in Ifanadiana District (population 220 000), with staggered rollout across communes. A prospective, population-representative cohort of 1600 households was surveyed in five waves. We studied associations between survival and HSS using a time-varying HSS intensity index, built from the commune-level start dates of 54 interventions, using Bayesian accelerated failure-time models with commune and survey-wave fixed effects. We assessed robustness to non-random rollout with commune-specific trends and a Gaussian copula correction, and estimated deaths averted and cost per life-year averted against a counterfactual excluding the partnership’s HSS interventions.

**Findings:** We analysed 14 044 individuals aged 0–69 years (median follow-up 6·8 years; 773 reported deaths). Each 10-percentage-point increase in HSS intensity was associated with 12% longer under-5 survival time (survival time ratio 1·12, 95% credible interval [CrI] 1·04–1·20; 1·11–1·12 across robustness models); there was no evidence of benefit at ages 5–69 years. Relative to the counterfactual, under-5 mortality was 10·2% (4·2–15·5) lower between 2014–23 and 21·7% (9·2–31·8) lower by 2023, reaching 34·5% (15·0–48·8) in the communes with the longest exposure. An estimated 1388 under-5 deaths (545–2494) were averted, at US$790 (440–2015) per life-year averted (nominal). Annual spending on the HSS intervention rose from US$6 per Ifanadiana resident in 2014 to US$22 in 2023 (nominal), while national health expenditure per capita fell from US$23 to US$18.

**Interpretation:** This study provides novel evidence that integrated HSS, delivered through a sustained MoPH—NGO partnership at per-capita spending comparable to essential-service benchmarks, reduced under-5 mortality at population scale despite epidemics, cyclones and falling national health expenditure. Because benefits grew over 9 years, shorter evaluations may underestimate the effects of HSS.

**Funding:** Herrnstein Family Foundation, Mulago Foundation, Partners For Equity, CRI Foundation, Wagner Foundation, Sall Family Foundation, Rippleworks, Dovetail Impact Foundation, Cartier Philanthropy, Crown Family Philanthropies, IZUMI Foundation, unrestricted philanthropic funding to Pivot, James S McDonnell Foundation, and Harvard Global Health Institute.

## Introduction

Across 137 low- and middle-income countries (LMICs), 8·6 million deaths each year are attributable to low healthcare utilisation and poor-quality care. ^1^ Modelling studies suggest that scaling up low-cost interventions, such as antimalarials, oral rehydration therapy, and antibiotics, could reduce under-5 mortality by 50–63%. ^2,3^ These estimates assume intervention coverage above 90%, equate real-world with clinical efficacy, and do not account for competing causes of death, leaving unclear how much of this reduction is achievable in practice.

In resource-limited settings, delivering effective interventions within routine care requires integration with health systems, whose building blocks include the health workforce, service delivery, supply chains for essential medicines, health information systems, financing, and governance. ^4^ Despite the strong plausibility that expanding essential services through health system strengthening (HSS) improves population health, prospective studies have rarely demonstrated statistically significant population-level mortality effects. ^5^ Instead, the available evidence consists largely of uncontrolled trends over time, ^6^ model-based extrapolations, ^2,3^ or retrospective evaluations using post-hoc counterfactuals. ^7–9^ Studies explicitly designed to address these limitations have reported inconsistent results. ^10,11^ This gap reflects the challenges of evaluation as much as the performance of the interventions: scaling a single clinical intervention, however effective, may not produce detectable population-level mortality effects, ^12^ while improving the complex local systems required to reduce all-cause mortality complicates experimental design and causal estimation. ^5,13^ As a result, fundamental questions persist about how HSS can deliver population-level mortality reductions at scale, and at what cost.

These questions are most consequential in sub-Saharan Africa, where mortality attributable to low-quality healthcare and under-utilisation of services is highest, and where most maternal and under-5 deaths worldwide occur.^1,14^ In Madagascar, a partnership between the Ministry of Public Health and a non-governmental organisation has created a model district health system, which aims to strengthen all levels of care with a staged implementation beginning in 2014. Here, we use the quasi-experimental rollout of this intervention, with nine years of longitudinal population and programme data, to estimate survival across all ages as a function of time-varying, individual-level HSS intensity, and to estimate intervention cost-effectiveness.

**Research in context**

**Evidence before this study**

We searched MEDLINE, Embase, CENTRAL, CINAHL, Global Health, Africa-Wide Information, and Web of Science from database inception to March 6, 2026, with no language restrictions, using terms combining (“health system*” OR “health system strengthening” OR “primary health care”) AND (“child mortality” OR “under-5 mortality” OR “infant mortality” OR “neonatal mortality”) AND (“sub-Saharan Africa” OR “Africa South of the Sahara”).

Evidence on health system strengthening (HSS) and mortality consists largely of uncontrolled trends over time, model-based extrapolation, or retrospective evaluations against post-hoc counterfactuals. Where comparison areas or randomisation were used, benefits were mostly small or absent: an evaluation of the Accelerated Child Survival and Development programme across 11 West African countries found no significant under-5 survival benefit. The Millennium Villages Project across 10 African countries reported no midline benefits relative to comparison areas, and its reported endline reduction in under-5 mortality was driven by a single country (Nigeria). A 2024 cluster-randomised trial of whole-systems improvement in that same country found no child survival benefit.

Measurement of HSS has been a challenge for studying how interventions affect health outcomes. A stepped-wedge trial in Togo, which randomised the rollout of an HSS package across four districts, found a 29% lower hazard of under-5 death but modelled exposure as a binary indicator rather than a continuous measure of HSS intensity. Granular spatio-temporal measurement of HSS could establish dose-response relationships between interventions and outcomes but is thus far lacking.

Earlier work by our group in Madagascar, using the cohort analysed here, documented increases in health service utilisation and coverage alongside declines in under-5 mortality in the area where an integrated district-level HSS intervention was first implemented. That study compared two areas within the district that differed at baseline. Because the intervention was rolled out gradually in the second area and exposure to its components varied within areas and over time, the study did not formally attempt to estimate impacts on under-5 mortality through a binary intervention-control contrast.

**Added value of this study**

We followed a population-representative cohort of 14 044 individuals over nine years in Ifanadiana, a rural district of Madagascar, linking individual survival to a time-varying, commune-level measure of HSS intensity built from the start dates of 54 interventions, rather than to a binary intervention–control contrast. Each 10-percentage-point increase in HSS intensity was associated with a 12% gain in under-5 survival time (survival time ratio 1·12, 95% credible interval 1·04– 1·20). The partnership between the Ministry of Public Health (MoPH) and a non-governmental organisation (NGO) averted an estimated 1388 under-5 deaths (545–2494) at a comprehensive cost of US$790 (440–2015) per year of life lost (YLL) averted. When district hospital costs were excluded, the cost of HSS at the primary care level was US$466 (259–1189) per YLL averted, for the same survival gains. Estimates were unchanged under two checks for unmeasured confounding. We did not detect consistent benefits at ages 5–69.

**Implications of all the available evidence**

Integrated HSS delivered through the public health system can reduce under-5 mortality at population scale, with reductions holding through repeated political transitions, natural disasters and epidemics. The cost of the MoPH—NGO partnership was US$22 per Ifanadiana resident in 2023 (nominal), below the US$34 per capita (2002 US$) the WHO Commission on Macroeconomics and Health estimated for essential services, and the additional investment costs of US$25–65 per capita (2014 US$) that Stenberg and colleagues projected low-income countries need to strengthen primary health care by 2030. Achieving these results required sustained partnership and investment. Future HSS programmes should integrate prospective evaluations designed to measure long-term effects.

## Methods

### Study design

In this prospective, population-representative cohort study, we assessed the effect of an integrated HSS intervention on all-cause mortality in Ifanadiana District, Madagascar, between 2014 and 2023, using a non-randomised, quasi-experimental design. Ifanadiana is a rural district in southeastern Madagascar with rugged terrain and transportation limited by a single paved road. The district comprises 13 communes, each served by a level 2 primary health centre (PHC2) and subdivided into fokontany, clusters of villages (appendix p 2). At baseline in 2014 the population was 221 000, of whom an estimated 18% were younger than 5 years; 73% of households lived in extreme poverty.^15^

Our analysis focused on commune-level HSS interventions; the staggered rollout of HSS across the commune and its fokontany and PHC2 allowed for estimating the dose-response relationship between time-varying HSS intensity and survival. Intervention allocation was not randomised, for operational and ethical reasons (appendix p 2). Over the study period, the district experienced outbreaks of plague (2017), measles (2019), COVID-19 (2020–2022), and two major tropical cyclones; these district-wide shocks were absorbed by wave fixed effects (appendix pp 18–21). District-level interventions—e.g., leadership support, hospital strengthening, and medicine supply chain management—were accounted for analytically, but did not enter the HSS index as they lacked commune-level variation (appendix pp 8–15).

### Participants

Mortality and household data came from the Ifanadiana Health Outcomes and Prosperity Longitudinal Evaluation (IHOPE), a population-representative survey implemented by the Madagascar National Institute of Statistics (INSTAT) with questionnaires adapted from the Demographic and Health Surveys (DHS). ^15,16^ A two-stage stratified design sampled 80 clusters of 20 households from enumeration areas mapped in the 2009 national census, allocated equally between the area where the intervention began and the remainder of the district. One commune selected for the intervention was reassigned to the expansion area before implementation began, giving 33 and 47 clusters (appendix pp 2–3). Sample size and power calculations, specified for the original difference-in-differences design, are reported in the appendix.

Between April and June, 2014, 1522 households were surveyed and followed up in 2016, 2018, 2021 (delayed by the COVID-19 pandemic), and 2023. Households absent or declining were replaced from a pre-populated list within the same cluster and followed in subsequent waves. Household response rates exceeded 94% at every wave. 74·4% of individuals surveyed in 2014 were present in 2023. Those lost to follow-up were similar to those followed up on baseline wealth, distance to a health centre, sex, age and study area (appendix pp 3–4).

The study was approved by the Madagascar National Ethics Committee (041/MSANP/SG/AGMED/CERBM) and the Harvard Medical School institutional review board (IRB16-0347). Adults gave verbal informed consent; informed consent for children was given by a parent or guardian.

### Procedures

Beginning in October 2014, the Madagascar Ministry of Public Health (MoPH), in partnership with the non-governmental organisation (NGO) Pivot, implemented an HSS intervention spanning all three levels of the public health system—community, primary health centre, and district hospital—and the six WHO health system building blocks. ^4^ Clinical interventions focused primarily on maternal, neonatal, and child health, nutrition, and infectious disease alongside general health systems improvement. Interventions with commune-level variation included health-workforce recruitment and professionalisation at health-centre and community levels; construction of 93 community health posts; proactive door-to-door care; integrated management of childhood illness and acute malnutrition; maternal waiting homes; health-centre construction, renovation and electrification; medicine and supply-chain management; removal of user fees; and a 24-hour ambulance referral network. Interventions and their assignment to building blocks are summarised in the panel and listed in full in the appendix (pp 8–15). ^16^

HSS intervention rollout was staggered, beginning in 2014 in Ifanadiana, Kelilalina, Ranomafana, and Tsaratanana communes, defined as the initial intervention area (figure 1A), with all communes supported by December 2023. District-wide components were nominally available from 2014, although access remained constrained in remote communes by travel time and road conditions. Concurrent non-Pivot programmes, including a World Bank facility-delivery voucher scheme (2014–17) and community health programmes supported by the US Agency for International Development, were included in the HSS index.

**Fig. 1.**
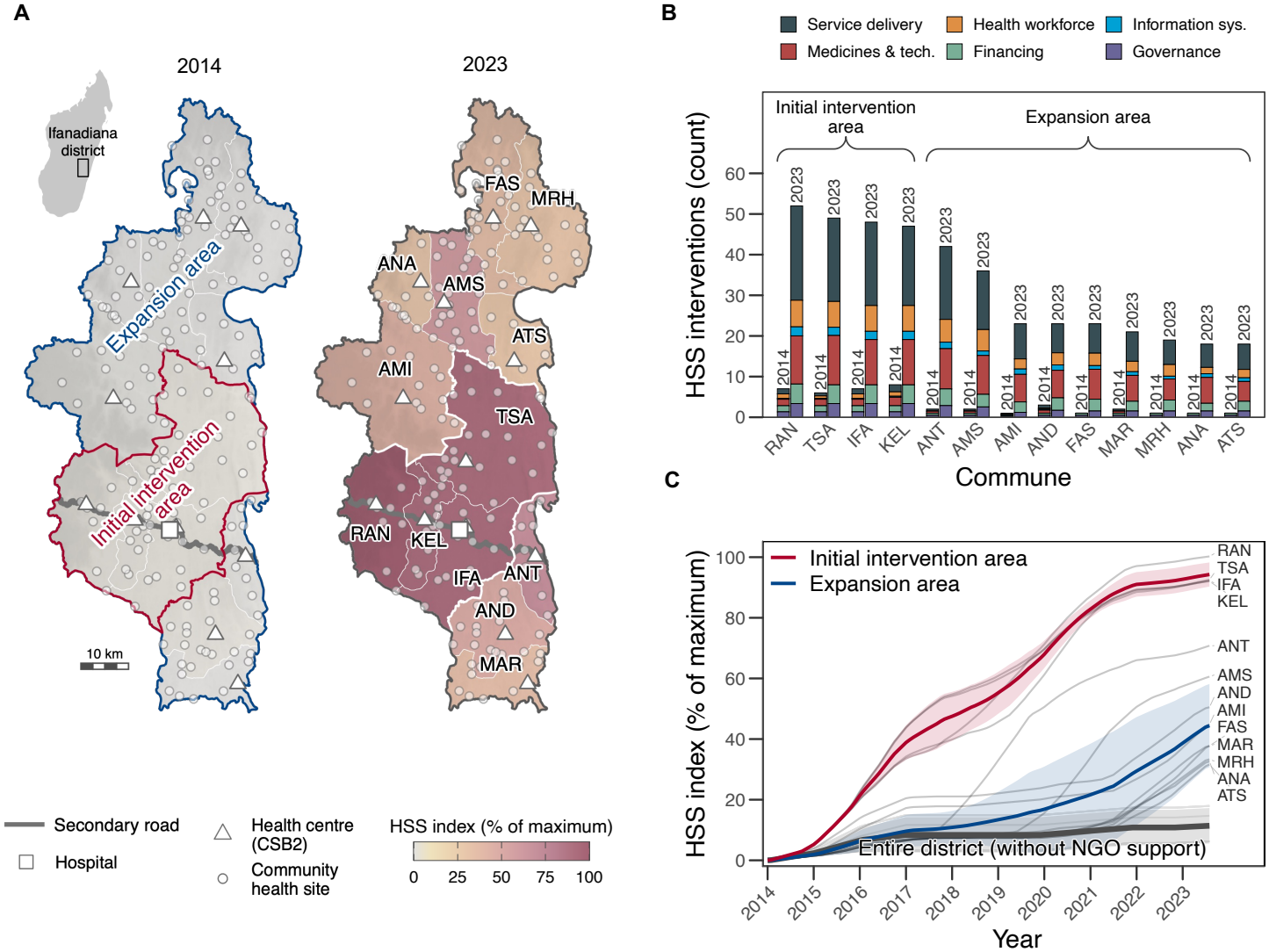
Health system strengthening (HSS) intervention rollout across space and time. **(A)** Location of Ifanadiana district within Madagascar, and the commune-level HSS index in 2014 and in 2023; each map shows the mean of the monthly index over that year. **(B)** Evolution of the number of HSS interventions implemented by commune, grouped by WHO health systems building block, from 2014 to 2023 (multiple assignment permitted, weighted counts shown). **(C)** Change in HSS index over time by commune. Grey lines represent the HSS index computed from interventions implemented without non-governmental organisation (NGO) involvement across all 13 communes, ie the HSS index without NGO support. Thick lines and shaded bands show the mean *±*1 standard deviation across communes, with communes weighted equally. Commune codes: AMI = Ambohimiera; AMS = Ambohimanga du Sud; ANA = Analampasina; AND = Androrangavola; ANT = Antaretra; ATS = Antsindra; FAS = Fasintsara; IFA = Ifanadiana; KEL = Kelilalina; MAR = Marotoko; MRH = Maroharatra; RAN = Ranomafana; TSA = Tsaratanana. CSB2 = level 2 primary health centre (centre de santé de base).

Interviews were conducted face-to-face with women and men aged 15–49 years about all adults and children who were usual residents of or visitors to the household. Vital status and dates of death were reported by the household head with the standard DHS household roster, and for children born to women aged 15–49 years, DHS full birth histories were recorded. From 2018 onwards, data were collected on tablets and rosters were pre-populated from the preceding wave. No cause-of-death information was collected. Sex was reported by the household head as male or female; race and ethnicity were not recorded.

HSS intervention exposure was captured using a time-varying, multidimensional HSS intensity index, assigned to each individual by commune of residence and date of interview. Two investigators (MHB, KEF) independently mapped each intervention to one or more of the six WHO building blocks, with disagreements resolved through discussion. Each intervention was counted over a two-year moving window ending at the date of interview, contributing the share of that window for which it had been active, and these shares were summed within each block. A moving window was preferred to assignment at the start of each inter-wave interval, which would have introduced bias from the varying length of the inter-wave intervals. Each block sum was divided by the highest value observed for that block anywhere in the district over the study period, and the six blocks were averaged with equal weights. This structure was adopted from the composite coverage index, ^17^ with counts of active interventions in lieu of coverage proportions. The index is reported as a percentage: 0 denotes no measured HSS activity and 100 the most intense HSS exposure observed in the district. The HSS index measures intervention intensity, not population coverage, and its scale is specific to this district and study period. A counterfactual HSS index included only interventions implemented without NGO involvement. The formal definition, the intervention-to-block mapping, and analysis with an alternative, simplified, index (as a robustness check) are provided in the appendix (pp 15–16). Commune boundary changes were reconciled to the 2014 scheme (p 2).

### Outcomes

The outcome was all-cause mortality below age 70 between February, 2014, and June, 2023, analysed within five age groups (*<*5, 5–14, 15–49, 50–59, and 60–69 years). The first three bands follow UN Inter-agency Group for Child Mortality Estimation and DHS reporting conventions. ^18,19^ Older adults were divided at 60 because age-specific mortality rose roughly 2·5-fold between the two groups, which a single hazard shape could not span (appendix pp 18–21). Survival time was the interval from the preceding survey wave, or from birth for children born during follow-up, to the current wave or the reported date of death. All person-time was anchored to Jan 1, 2014, so that individuals interviewed on different dates within a wave shared a common time origin. Because entry and exit times shifted equally, follow-up duration was unaffected; residual variation in interview date was adjusted for using a within-wave timing term. The roster records month and year of death, so a day was drawn at random within the reported month, and a month where the month itself was missing (42 of 659 roster deaths, 6·4%). The birth histories instead record age at death, which for a child entering at birth is the survival time itself—known to the day for 86 of the 360 under-5 deaths (23·9%), whose median survival was 2 days, and to the completed month or year otherwise. Every resulting date was then constrained to fall within the inter-survey window in which the death was reported; the few dates that fell outside their window were handled as described in appendix pp 4–8.

### Statistical analysis

We estimated the effect of HSS intensity on survival time (years from wave start to death or censoring) using Bayesian accelerated failure time (AFT) models, fitted with household survey weights and adjusted for age group, relative age within age group, sex, time-varying household wealth, wave fixed effects, timing of survey within wave, commune fixed effects, and household-level random intercepts. The primary estimand was the dose-response relationship between HSS intensity and survival time, with an HSS intensity interaction with age group providing age-specific effects. AFT models were used because they do not require the proportional hazards assumption of the Cox model. Coefficients were exponentiated and are reported as survival time ratios (STR), where STR*>*1 indicates longer survival at higher HSS intensity. Models were fitted with the brms package in R (version 4.4.2); the Weibull distribution was selected from four candidate families by leave-one-out cross-validation, and the Weibull shape parameter was modelled as a function of age group, giving each age group its own hazard shape. Sceptical priors centred on zero shrink estimates towards the null. Crude mortality rates and Kaplan–Meier curves are reported in the appendix (pp 16–17), together with covariate definitions, the full model specification, priors and convergence diagnostics (pp 18–21).

Mortality rates were derived from the fitted model by predicting expected survival time for every episode, converting each prediction to a probability of death over the follow-up length of that episode under the fitted Weibull, and aggregating over survey-weighted person-time within age group and wave. The same episodes were then predicted with the counterfactual HSS index, and deaths averted were obtained by applying the resulting rate difference to the district population at risk. Both procedures are described in the appendix (pp 18–21). We checked the counterfactual estimates against an Oaxaca–Blinder decomposition of the mortality difference between the two areas (appendix pp 25–26).

Because road access and proximity to the district capital partly determined rollout order and intensity, we estimated further specifications to test whether the dose-response estimate reflects selection rather than the intervention: models allowing mortality trajectories to differ by accessibility or hospital distance, a Gaussian copula correction, and an instrumental variable in control-function form. These, together with sensitivity analyses on the random-effects structure and an alternative index construction, are reported in the appendix (pp 26–30), and sensitivity to the choice of priors in pp 23–25.

We estimated the incremental cost per year of life lost (YLL) averted and per disability-adjusted life-year (DALY) averted, using posterior draws from the survival model to estimate deaths averted at the observed HSS intensity relative to the counterfactual index, which excluded all MoPH—NGO partnership interventions. HSS delivery costs for 2014–2023 were taken from the NGO’s audited financial statements, in nominal US dollars. Deaths averted were converted to life-years using the Global Burden of Disease (GBD) 2019 reference life table (life expectancy at birth 88·9 years), ^20^ rather than the life table for Madagascar, for comparability with published estimates; costs and life-years were discounted at 3%. ^21^ Cost components, the population denominator, excluded benefits, and a scenario excluding district hospital costs are described in the appendix (pp 30–36).

### Role of the funding source

Programme implementation and data collection were funded by Pivot from unrestricted philanthropic donations. The philanthropic funders had no role in study design, data collection, data analysis, data interpretation, writing of the report, or the decision to submit the manuscript. Household data were collected by INSTAT independently of the Pivot implementation team. All authors had full access to all the data in the study and accept responsibility for the decision to submit for publication.

***Panel:* Key health system strengthening (HSS) interventions, Ifanadiana district, Madagascar, 2014–2023**

Level of care: ^c^ community; ^p^ primary health centre; ^h^ district hospital; ^d^ district.

**Health workforce and quality of care**

- Human resources strengthening^c,h^
- Strengthening quality of care and clinical programmes^c,p,h^

**Infrastructure and equipment**

- Construction of community health sites^c^
- Health centre improvement (renovation)^p^
- Health centre improvement (expansion/new construction)^p^
- Health centre electrification^p^
- Facility renovations (paediatrics, infectious diseases, neonatal unit)^h^
- Specialised services strengthening^h^

**Maternal and neonatal health**

- Matron accompaniment^p^
- Family planning^p^
- Maternal waiting homes^p^

**Child health**

- Proactive community health^c^
- Integrated management of childhood illness (IMCI)^c,p^
- Malnutrition management^c,p,h^

**Infectious diseases**

- Malaria testing and treatment^c,p,h^
- Tuberculosis testing and treatment with social support^p^
- HIV testing and treatment^h^
- Hepatitis B testing and treatment^h^
- Antibiotic resistance^h^
- COVID-19^h,d^

**Medicines, supplies and logistics**

- Supply chain strengthening^c,p,h,d^
- Stock management strengthening^c,p,h,d^
- Infection prevention and control^p,h^
- Risk and disaster management^h,d^

**Referral and transport**

- Ambulance network^c,p,h,d^
- Transport via non-rolling stretcher^c^

**Financial access and social support**

- User fee removal^c,p,h^
- User fee removal for child delivery and IMCI (World Bank PAUSENS programme)^p^
- Malnutrition support kits^c,p^
- Birth support kits^p^
- Mother food support for facility delivery^p^
- Tuberculosis food support^p^
- HIV food support^p^

Levels include delivery within broader programmes (e.g., community IMCI). Interventions with commune-specific rollout dates enter the HSS index; those with one district-wide start date, mostly hospital-level, do not. The World Bank Emergency Support to Critical Education, Health and Nutrition Services Project (PAUSENS) was implemented without Pivot involvement. Commune-specific rollout dates and the full intervention list are given in the appendix (pp 8–15).

## Results

This study recruited 1600 households with 14 044 individuals: 5645 (40·2%) in the initial intervention area and 8399 (59·8%) in the expansion area (figure 1A; participant characteristics in table 1, flowchart in figure S1). Among study households, 81·8% (1309/1600) were present across all five waves; median follow-up rates for successive waves were 95·5% (households), 87·1% (individuals aged 5+), and 84·8% (individuals *<*5). 4421 individuals (31%) entered the cohort before age 5, 2645 of them at birth. Individuals in the two areas were similar in age, sex, wave of entry, follow-up time, and travel time to the nearest health centre. Households in the initial intervention area had a higher upper-quartile wealth index

**Table 1.** Study sample characteristics. Follow-up time = total person-time contributed across all waves. Survey wave first observed = year of the survey. Health centre distance = distance to the nearest health centre from the household. DHS wealth score = household wealth score at enrolment, relative to 2014 baseline, calculated using the Demographic and Health Survey (DHS) methodology (mean = 0, standard deviation = 1).

| **Characteristic** | **Entire sample<br>(n = 14 044)** | **Intervention area<br>(n = 5645)** | **Expansion area<br>(n = 8399)** |
|---|---|---|---|
| Age at first survey (years) | 11 (2, 23) | 11 (3, 24) | 10 (2, 22) |
| Age group (years) |  |  |  |
| <5 | 4421 (31%) | 1653 (29%) | 2768 (33%) |
| 5-14 | 4125 (29%) | 1698 (30%) | 2427 (29%) |
| 15-49 | 4767 (34%) | 1967 (35%) | 2800 (33%) |
| 50-59 | 521 (3·7%) | 242 (4·3%) | 279 (3·3%) |
| 60-69 | 210 (1·5%) | 85 (1·5%) | 125 (1·5%) |
| Female | 7124 (51%) | 2893 (51%) | 4231 (50%) |
| Survey wave first observed |  |  |  |
| 2014 | 7672 (55%) | 3089 (55%) | 4583 (55%) |
| 2016 | 2878 (20%) | 1162 (21%) | 1716 (20%) |
| 2018 | 1405 (10%) | 585 (10%) | 820 (9·8%) |
| 2021 | 1733 (12%) | 678 (12%) | 1055 (13%) |
| 2023 | 356 (2·5%) | 131 (2·3%) | 225 (2·7%) |
| Follow-up time (years) | 6·8 (3·2, 9·1) | 6·8 (3·5, 9·1) | 6·8 (3·1, 9·1) |
| Survey waves observed | 3 (2, 4) | 3 (2, 4) | 3 (2, 4) |
| DHS wealth score (household, at enrolment) | -0·4 (-0·5, -0·1) | -0·3 (-0·5, 0·3) | -0·4 (-0·6, -0·2) |
| Health centre distance (km) | 6·9 (4·2, 10·1) | 6·4 (4·2, 10·1) | 7·0 (4·1, 10·2) |

(0·3 versus *−*0·2; table 1).

Key HSS interventions rolled out between June 2014 and July 2023 are listed in the panel. The MoPH—NGO partnership interventions followed a staged rollout that started in the initial intervention area and, by 2023, had reached all communes and strengthened all six WHO HSS building blocks (figure 1A–B). Most of the changes in the HSS index over time were attributable to the MoPH—NGO partnership; the HSS index rose to 93 (out of 100) in the initial intervention area and 44 in the expansion area by July 2023 (figure 1C). The highest (counterfactual) HSS index value without NGO support would have been 18.

The study took place in a high-mortality setting. Before implementation (2010–14), district-level under-5 mortality was 160 per 1000 live births (95% confidence interval [CI] 143–178), 2·4 times the national estimate for the same years (68 per 1000, 90% uncertainty interval 61–75). ^18^ There was no indication of falling mortality rates nationally or at the district level pre-intervention (figure 2A). However, the initial intervention area had 20·8% (*−*1·4 to 39·7) lower under-5 mortality than the expansion area at baseline: 139 (95% CI 114–166) versus 172 (150–196) per 1000 live births, equivalent to 29·9 and 37·7 per 1000 person-years (figure 2B). Because of this imbalance, effect estimates relied on within-commune variation in HSS intensity rather than between-area comparisons.

**Fig. 2.**
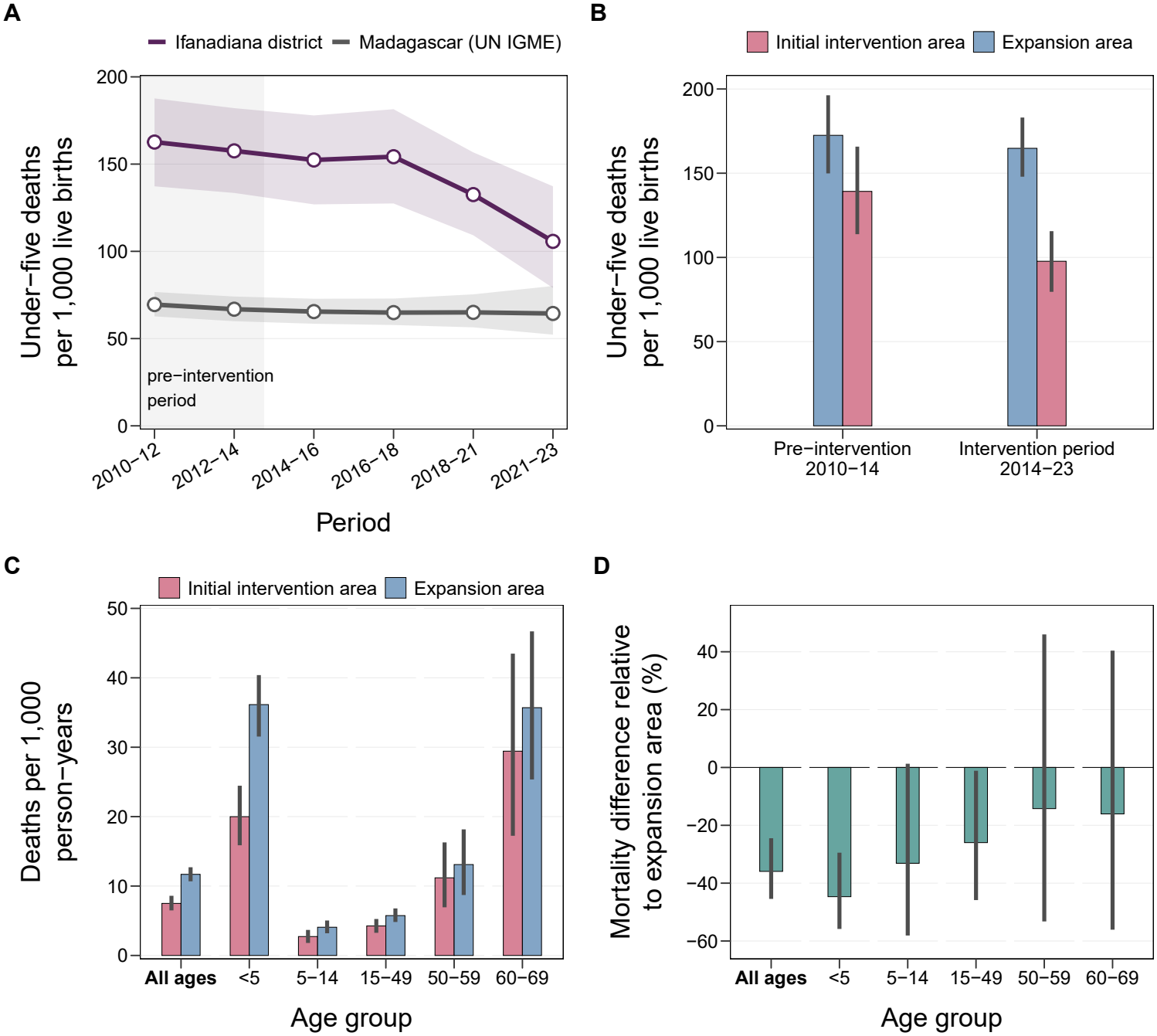
Mortality trends over time, by area, and age group. (A) Deaths per 1000 live births in Ifanadiana district and for Madagascar at the national level. Uncertainty in national estimates is provided as a 90% interval by the United Nations Inter-agency Group for Child Mortality Estimation (UN IGME). ^18^ All other error bars and shaded areas represent 95% confidence intervals. In (A–B) deaths per 1000 person-years from the Ifanadiana Health Outcomes and Prosperity Longitudinal Evaluation (IHOPE) data are converted to deaths per 1000 live births for comparability with UN IGME data. (B) Mortality pre-intervention and during the intervention period in the initial intervention and expansion area. (C) Age-standardised mortality rate and age-specific mortality rates per 1000 person-years by area. (D) The same contrast as in (C) expressed as a relative difference, 100 *×* (intervention *−* expansion)*/*expansion, so that negative values indicate lower mortality in the initial intervention area.

Over the 2014–2023 intervention period, 773 deaths among study participants were recorded, 236 in the initial intervention area and 537 in the expansion area. Under-5 mortality during follow-up was 44·7% (29·5–55·8) lower in the initial intervention area than in the expansion area (20·0 [95% CI 15·9–24·5] versus 36·1 [31·5–40·4] deaths per 1000 person-years); differences at ages 5–69 were smaller and less certain (figure 2C–D; appendix pp 16–17).

We modelled the HSS intensity-survival dose-response relationship directly: each 10-percentage-point increase in the HSS index was associated with a 12% mean under-5 survival time benefit (STR 1·12, 95% credible interval [CrI] 1·04–1·20; posterior probability of benefit 0·999), corresponding to 1·4 (0·6 to 2·6) deaths averted per 1000 person-years or a 5·4% (2·1 to 8·4) reduction in under-5 mortality (table 2). There was no evidence of benefit at ages 5–69, where point estimates were close to the null or in the opposite direction and all credible intervals crossed the null (figure S3; appendix pp 21–23). The under-5 survival benefit was consistent across all models, including minimally and fully adjusted models, a simplified HSS index, and instrumental variable and Gaussian copula corrections for potential confounding from non-random allocation of the intervention (figure S6; appendix pp 26–30). Modelled two-year survival of children under 5 narrowed towards that of individuals aged 5–69 as HSS intensity increased, from a difference of 3·5 to 1·5 percentage points (figure S4; appendix pp 21–23).

**Table 2.** Under-5 mortality reductions estimated in this study, by type of comparison. All estimates are from the Weibull accelerated failure time model, with 95% credible intervals. For the counterfactual comparisons, the reference rate is the under-5 mortality rate under the counterfactual without NGO support; the absolute and relative reductions are both differences from that rate, each formed within a single posterior draw before summarising. Indented rows are components of the row above. Abbreviations: py = person-years; HSS = health system strengthening; MoPH = Ministry of Public Health; NGO = non-governmental organisation.

| **Comparison** | **Reference rate per 1000 py** | **Absolute reduction per 1000 py** | **Relative reduction** | **Interpretation** |
|---|---|---|---|---|
| **Dose-response relationship** |  |  |  |  |
| Per 10-percentage-point increase in HSS index | — | 1·4 (0·6–2·6) | 5·4% (2·1–8·4) | Change in under-5 mortality per 10-percentage-point increase in measured HSS intensity |
| **Counterfactual comparisons** (impacts attributable to the MoPH—NGO partnership) |  |  |  |  |
| Entire district | 30·4 (19·5–44·8) | 3·1 (1·2–5·5) | 10·2% (4·2–15·5) | Reduction attributable to the partnership, averaged across the district |
| expansion area only | 33·6 (22·0–49·0) | 1·8 (0·7–3·4) | 5·6% (2·2–8·6) | Attributable reduction in the expansion area |
| initial intervention area only | 25·0 (15·9–37·9) | 5·1 (2·0–9·3) | 21·0% (8·8–30·7) | Attributable reduction in the initial intervention area |
| Entire district at maximum observed intensity | 30·4 (19·5–44·8) | 11·7 (4·9–20·2) | 39·4% (17·5–54·9) | Reduction if every commune had reached the highest intensity observed; extrapolated above the intensity most communes attained |

We estimated the impact of the partnership by contrasting observed HSS intensity with the counterfactual without NGO support (figure 1C). Under the observed HSS intensity, district-wide under-5 mortality was 10·2% (4·2 to 15·5) lower than the counterfactual over 2014–2023 (table 2) and 21·7% (9·2 to 31·8) lower by 2023 (figure 3). Mortality reductions were larger in the initial intervention area (21·0%, 8·8 to 30·7) than in the expansion area (5·6%, 2·2 to 8·6); they increased over the study period, reaching 34·5% (15·0 to 48·8) and 16·6% (6·8 to 25·0), respectively, by 2023 when HSS intensity was highest (figure 3). Had all communes sustained the highest intensity observed in the district, mortality would have been reduced by an estimated 39·4% (17·5 to 54·9) (table 2).

**Fig. 3.**
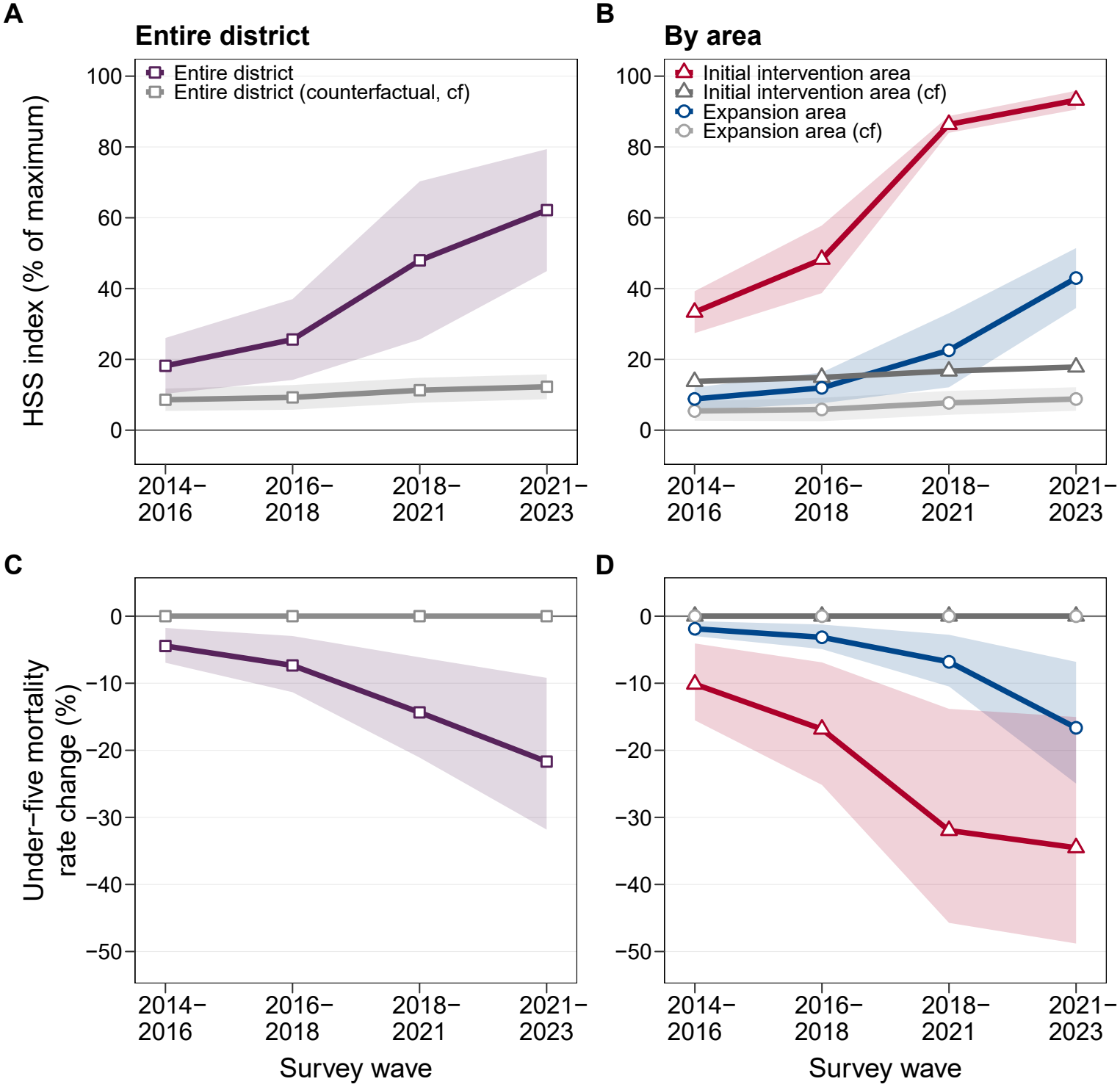
Health system strengthening (HSS) intensity and under-5 mortality rate change. Colour distinguishes the observed scenario under the MoPH—NGO partnership from the counterfactual scenario without NGO support (grey, shown in figure 1C); shape distinguishes the initial intervention area (▴) from the expansion area (*•*). (A–B) HSS index as a percentage of the maximum index, with 95% intervals from a delete-one jackknife over communes. (C–D) Under-5 mortality rate change relative to the counterfactual scenario, in per cent, with 95% credible intervals; the counterfactual is drawn on the zero line, against which the percentages are measured, and its interval is zero by construction. Each point summarises the interval since the preceding survey. MoPH = Ministry of Public Health. NGO = non-governmental organisation.

At the population level, the HSS partnership averted an estimated 1388 under-5 deaths (95% CrI 545–2494) and 36 328 YLLs (95% CrI 14 247–65 269). MoPH—NGO partnership HSS spending per Ifanadiana resident was US$6 (nominal) in 2014 and US$22 in 2023. Over the same period, national health expenditure per capita fell from US$23 to US$18 (figure 4A). Our more conservative estimate of the comprehensive NGO cost was US$790 (95% CrI 440–2015) per under-5 YLL averted (figure 4B). Adding non-fatal burden gave US$760 (423–1939) per under-5 DALY averted. Because district hospital interventions did not vary between communes and so did not enter the HSS index, we also recalculated both ratios without district hospital costs: US$466 (259–1189) per YLL and US$449 (250–1144) per DALY averted. An alternative estimate for the full intervention, based on a transaction-level review of costs attributable to HSS, is presented in the appendix (pp 30–36).

**Fig. 4.**
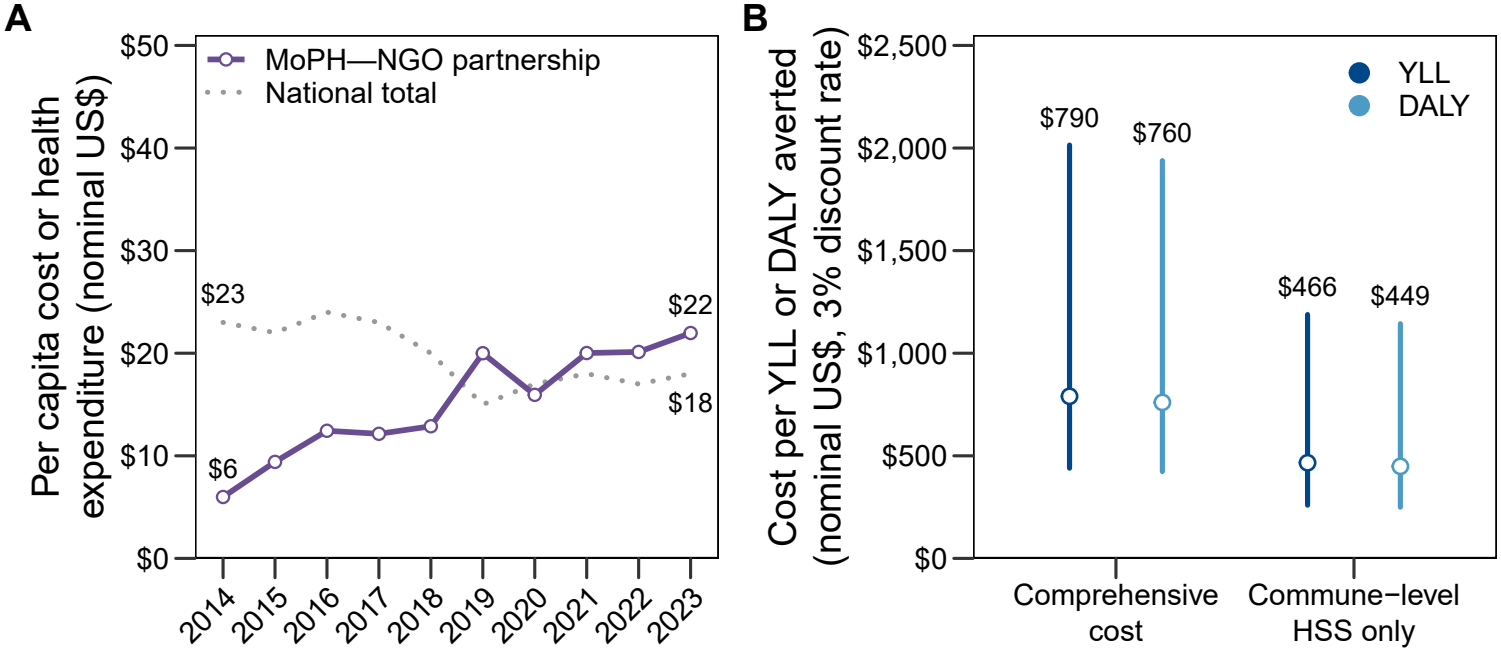
Costs and cost-effectiveness of health system strengthening (HSS). (A) Per capita cost of HSS delivery in Ifanadiana District and national health expenditure per capita, 2014–2023. (B) Cost per under-5 year of life lost (YLL) and disability-adjusted life-year (DALY) averted, for the comprehensive cost and for commune-level HSS only (excluding district hospital costs), with 95% credible intervals; costs and health outcomes are discounted at 3%. All values are in nominal US dollars. MoPH = Ministry of Public Health. NGO = non-governmental organisation.

## Discussion

We conducted a prospective longitudinal study in a rural district of Madagascar to assess the 9-year impacts of an integrated HSS intervention, which strengthened all six WHO building blocks. Under-5 mortality was an estimated 10·2% lower district-wide and 21·0% lower in the initial intervention area than without the HSS partnership, and would have been 39·4% lower had every commune sustained the highest HSS intensity observed. These estimates were consistent across modelling strategies and adjustments for confounding.

Our study focused on a complex, evolving, real-world health system intervention, implemented through an MoPH—NGO partnership. Such efforts are difficult to evaluate, with no gold standard approach, and trade-offs between robust study design, intervention adaptation, and generalisability considerations. ^22^ Past studies have privileged randomised evaluations ^10^ and multi-country designs, ^8,13^ typically over short intervention time frames of 2–4 years, and have mostly found small under-5 mortality impacts, if any.^10,13^ An exception is a 5-year stepped-wedge trial of integrated primary care in Togo, which reported a 29% lower hazard of under-5 death (95% CI 4–48), ^11^ comparable to our 21·0% reduction in the initial intervention area. We showed 9-year sustained under-5 benefits of an MoPH—NGO partnership, with impacts that increased over time despite broader political, economic, and epidemiological vulnerability.^23^

The comprehensive cost of NGO support was US$790 (95% CrI 440–2015) per YLL averted and US$760 (423–1939) per DALY averted. These estimates are conservative: they omit benefits from hospital services and other district-wide interventions (absorbed by fixed effects), productivity gains, time saved by patients and caregivers, and lower out-of-pocket spending, but include facility renovations at full cost. Excluding hospital expenses reduced the cost estimate by nearly half. Government spending, unavailable at district level, was assumed unchanged by the partnership.

At approximately US$22 per person per year at endline (nominal), HSS spending was below earlier benchmarks for essential health services: the WHO Commission on Macroeconomics and Health estimated US$34 per capita by 2007 (2002 US$), Stenberg and colleagues projected that primary health care in low-income countries would need US$65 per capita by 2030 (2014 US$), and the Millennium Villages Project planned US$47 per capita for health. ^8,24,25^ A number of single-intervention studies have shown lower estimated cost ranges per DALY averted—e.g. deworming US$83–$326, ^26^ insecticide-treated bednets US$8–$110, ^27^ and RTS,S malaria vaccine US$44–$279. ^28^ However, such estimates typically derive from vertically delivered interventions under controlled research conditions; the full cost of scaling interventions within public health systems is often unknown. ^29^ Moreover, effective interventions need not have large population-level effects. Of two recent multi-country evaluations of the RTS,S malaria vaccine, a phase 4 study (n=45 000) found no significant mortality impact, ^12^ while a cluster-randomised evaluation with 1·3 million vaccinated children found a 13% mortality reduction. ^30^ The latter estimated that the vaccine averted 993 deaths, similar to our HSS estimate from a study sample of 14 044 in a population of 221 000.

While descriptive statistics showed lower mortality at all ages in the initial intervention area, the survival models found no evidence of benefit at ages 5–69. The descriptive comparison does not separate HSS effects from pre-existing differences between the areas; the models absorb those differences using commune fixed effects. Many commune-level interventions targeted maternal and child health, and few deaths at ages 5–69 limited the power to detect potential benefits.

The study has limitations. While the quasi-experimental design strengthens inference, it does not eliminate the possibility of residual confounding. Programme rollout was not randomised: initial implementation prioritised communes that were more operationally accessible from the district capital, and accessibility may affect mortality through socioeconomic, epidemiological, or healthcare pathways independent of HSS intensity. We adjusted for socioeconomic and geographic characteristics, commune-level fixed effects, and secular trends, and conducted complementary sensitivity analyses, with consistent results across all models. Our main estimates rely on counterfactual analyses at hypothetical HSS intensity levels. These counterfactuals cannot be validated directly; we therefore triangulated them against an Oaxaca–Blinder decomposition, which gave consistent results (appendix pp 25–26). Survival was ascertained from vital status and dates of death, reported retrospectively by household respondents at discrete survey waves. Although this is the international standard for demographic data in LMICs, reporting bias cannot be excluded. The cohort had modest household replacement and individual loss to follow-up. Participants retained and lost to follow-up were similar on measured baseline characteristics, but differential attrition related to unmeasured or time-varying factors cannot be excluded. Deaths among adults aged 15–49 were too few to establish whether mortality fell in that band. Finally, our results show health gains under a decade-long sustained MoPH—NGO partnership in a single rural district, and may not transfer to other settings.

In conclusion, under-5 mortality fell substantially under a 9-year HSS intervention in rural Madagascar. Alongside earlier findings from this setting of higher service utilisation and coverage and reduced geographic barriers to care, ^16^ these results show that lower mortality followed measurable improvements in access to and quality of health care.

## Data Availability

Deidentified individual participant data from the IHOPE cohort used in this study, together with a data dictionary defining each field, will be made available to researchers whose proposed use of the data has been approved by INSTAT Madagascar and the IHOPE steering committee. Proposals should be directed to Ann C. Miller. We will make the analysis code publicly available on GitHub.

## Contributors

MHB, ACM, and FR conceived and designed the study. ACM and AG, as principal investigators of the IHOPE study, oversaw data collection, with HLR as liaison with Pivot and MR and SA overseeing fieldwork for the National Institute of Statistics of Madagascar (INSTAT). FR harmonised data from the five IHOPE waves and conducted the statistical analysis, with input from MHB, ACM, AG, KEF, and HLR as part of the IHOPE Longitudinal Study Collective. FR and MHB wrote the first draft of the manuscript. All authors contributed to interpretation of the data and to revision of the manuscript. ACM and FR accessed and verified the underlying data. All authors had final responsibility for the decision to submit for publication.

## Data sharing

Deidentified individual participant data from the IHOPE cohort used in this study, together with a data dictionary defining each field, will be made available to researchers whose proposed use of the data has been approved by INSTAT Madagascar and the IHOPE steering committee. Proposals should be directed to Ann C. Miller (Ann). We will make the analysis code publicly available on GitHub.

## Patient and public involvement

This study did not include individual patients. Prior to data collection, the researchers met with members of the Ministry of Public Health in Madagascar at the national and local levels to solicit input into the questionnaire design. INSTAT Madagascar conducted household survey pilot interviews prior to full-scale rollout; members of the public who participated in these pilots provided feedback about the questionnaires. During data collection, the heads of each fokontany, as representatives of the village, were consulted to obtain their approval to participate for the villages they represented. Dissemination of the larger study results was provided in meetings in Ifanadiana District, and specific results were disseminated to study participants in communes by community health workers.

## Acknowledgments

We acknowledge the contributions of the INSTAT team of data collectors, particularly Hery-Tiana Rahaniraka, Hery Moreno Randriamahefa, Ranaivozafindrahary Rokoto Ramakasoa, Tiana Parfait Olivier Ramahefarison, and Victor Rabeza. Their support with the data collection and management was crucial for the project. We are also grateful to the IHOPE cohort study participants, without whom this work would not be possible.

## Declaration of generative AI and AI-assisted technologies in the manuscript preparation process

During the preparation of this work, the authors used Claude Opus 5·5 (Anthropic) to assist with language editing, with the formatting of figures and tables, and with consistency checks between numerical values reported in the manuscript and the analysis outputs. The study design, initial draft of the manuscript, the data cleaning and merging, the statistical analysis, and all scientific claims are the authors’ own. The authors reviewed and edited the output as needed and take full responsibility for the content of the published article.

## Supplementary Materials

### S1 Study setting, health system structure, and rationale for the non-randomised allocation sequence

#### District characteristics and health system structure

Ifanadiana is a rural, primarily agrarian district in southeastern Madagascar, with a tropical wet climate, rugged terrain, and road access limited to national highway 25. The district comprises 15 communes, which average 10 000–15 000 people each. Every commune is served by a level 2 primary health centre (PHC2); more populous communes also have a more basic level 1 health centre (PHC1). Communes are subdivided into fokontany—clusters of villages averaging roughly 900 people—each served by two community health workers. Ifanadiana has one secondary-level district hospital, to which patients are generally referred via primary health centres; tertiary care is available in the neighbouring district of Fianarantsoa (university teaching hospital).

#### Rationale for the non-randomised HSS intervention rollout

The health system strengthening (HSS) intervention rollout, as part of the partnership between the Ministry of Public Health (MoPH) and the non-governmental organisation (NGO) Pivot, was designed for sustainable expansion within the existing health system and was therefore guided by operational feasibility, stakeholder input, and ethical considerations, all of which were shaped by geography. Because many of the interventions had established benefits from clinical trials, withholding them solely to maintain a research control group was considered unethical. Due to resource and operational constraints, implementation occurred in phases.

Implementation began in communes with access to the district capital and NGO headquarters, where the referral hospital, district pharmacy, and district medical office were based. The four initial intervention area communes (Ifanadiana, Kelilalina, Ranomafana, and Tsaratanana; see figure 1a) were all located along the national highway, the only paved road in the district. This strategy was chosen because delivering the programme effectively required district-level coordination and concerted implementation of supply-chain management, supervision, and training. Proximity to existing operations and key infrastructure directly affected the capacity of the partnership to deliver these functions, and initiating the intervention in randomly selected, dispersed communes would have risked compromising service quality where structural barriers were greatest. Interventions progressively expanded to the remainder of the communes, which benefitted from the infrastructure and capacity established during preceding phases. Evidence from economics supports this strategy: where critical infrastructure is scarce, shared infrastructure can make expansion into adjacent areas more effective than dispersed implementation. ^1^ The non-randomised, iterative programme rollout also allowed for adaptation and response to emerging health challenges such as cyclones and epidemics, permitting health benefits to be quantified in a complex, real-world system.

### S2 IHOPE sampling frame, sample size, and power

The Ifanadiana Health Outcomes and Prosperity Longitudinal Evaluation (IHOPE) household survey collected sociodemographic information on a population-representative sample from April, 2014, to July, 2023. Details of the study design are available in previous studies from our group. ^2–4^ The study targeted 1600 households in 80 clusters of 20 households each. ^2^ A two-stage stratified design was used: clusters were selected at random from the enumeration areas mapped during the 2009 national census, with half drawn from the area where the intervention began and half from the remainder of the district.

The sample size of 1600 households in 80 clusters was calculated to provide a baseline estimate of under-5 mortality in Ifanadiana District with a 15% margin of error on either side and a margin of error below 20% in each of the two strata, assuming that 15% of the baseline population was younger than 5 years (based on population data provided by the Madagascar National Institute of Statistics [INSTAT]) and a design effect of 1·2. Given a pre-study under-5 mortality estimate of 188 per 1000, this sample size provided 80% power at *α*=0·05 to detect a reduction to 100 per 1000 at 5 years in the intervention arm using a difference-in-differences model, and a 60% increase in two-week care-seeking for children younger than 5 years with acute illness.

These calculations were performed in 2014 to guide the original study design, which specified a difference-in-differences comparison of under-5 mortality between the two strata. The calculations are reported here for transparency about how the sample was arrived at, and they do not correspond to the estimand of the present analysis, which is the dose-response relation between time-varying HSS intensity and all-cause survival across all age groups. Precision for the present analysis is reported directly as the width of the posterior credible intervals.

Due to practical constraints, one commune originally selected for the Pivot intervention was ultimately allocated to the initial expansion area prior to intervention start, resulting in a higher number of clusters in the expansion area (47) than in the intervention area (33). Because the primary analysis models HSS intensity as delivered in each commune rather than as assigned at baseline, the reallocation reduces the precision of descriptive comparisons between the two areas but does not affect the dose-response estimand described in S9.

In 2016, a commune-level boundary change occurred; the Ampasionambo and Amiambe commune boundaries were redrawn, with two new communes being created, bringing the commune number in Ifanadiana district to 15. In our analyses, we used the original 13 communes present at baseline to retain geographically stable fixed effects and account for baseline differences. For our HSS index, we used the new commune scheme starting from 2018 to correctly assign intervention intensity to individuals from 2016 onwards. This reassignment affected 45 of the 1598 georeferenced households and 407 individuals, 2·9% of the analysis sample.

### S3 Follow-up, replacement, and attrition

Households that were absent or that refused were substituted with others from the same cluster using a pre-populated replacement list. All households, whether original or replacement, were followed across successive waves, with household response rates across survey waves ranging from 94·5% to 95·9%. Among households surveyed in 2014, 96·1% were still present at the 2023 follow-up. Individual follow-up rates across successive waves ranged from 88·1% to 89·6%, with 74·4% of individuals from 2014 still present in the 2023 data.

Of the 8310 individuals surveyed at baseline in 2014, 6564 (79·0%) were followed up and 1746 (21·0%) were lost to follow-up. A participant was counted as followed up if they were present at the 2023 wave or if a death was ascertained for them at any point during follow-up, since a death is an observed outcome rather than a loss; 445 of the 8310 baseline participants died during follow-up. Participants absent at an intermediate wave but present at a later one were likewise counted as followed up, because their follow-up was never censored; 5754 (69·2%) were seen at all five waves.

There was no strong evidence that participants lost to follow-up differed at baseline from those followed up (table S1). Standardised differences were below 0·1 for every characteristic: 0·046 for age at first survey, 0·046 for sex, 0·038 for the Demographic and Health Surveys (DHS) wealth score, 0·059 for study area (initial intervention versus expansion area), and 0·088 for distance to the nearest health centre. Taken together, these comparisons support the assumption of non-differential censoring. However, they are confined to characteristics measured at baseline and cannot rule out differential attrition on time-varying factors.

**Table S1.** Baseline characteristics of participants lost to follow-up and of those followed up. All characteristics shown here are measured at the 2014 baseline survey, before any of the attrition described here had occurred. Continuous variables are median (interquartile range) and categorical variables are n (%), as in table 1. A participant is counted as lost to follow-up if their follow-up ended before the 2023 wave and no death was ever ascertained for them; a participant whose death was ascertained was followed up, since the death is an observed outcome rather than a loss, and 445 of the 6564 participants in the followed-up column died during follow-up. The standardised difference is the difference in means divided by the pooled standard deviation, and is given separately for each level of a categorical variable; values below 0·1 are conventionally taken to indicate negligible imbalance. DHS = Demographic and Health Surveys. % = per cent. km = kilometres. n = number of participants.

|  | **Lost to follow-up**<br>(n = 1746) | **Followed up**<br>(n = 6564) | **Standardised difference** |
|---|---|---|---|
| Age at first survey (years) | 14·0 (7·0, 28·0) | 14·5 (7·0, 29·2) | 0·046 |
| Age group (years) |  |  |  |
| <5 | 320 (18·3%) | 1088 (16·6%) | 0·046 |
| 5-14 | 557 (31·9%) | 2181 (33·2%) | 0·029 |
| 15-49 | 743 (42·6%) | 2719 (41·4%) | 0·022 |
| 50-59 | 79 (4·5%) | 353 (5·4%) | 0·040 |
| 60-69 | 31 (1·8%) | 129 (2·0%) | 0·014 |
| 70+ | 15 (0·9%) | 81 (1·2%) | 0·037 |
| Female | 854 (48·9%) | 3360 (51·2%) | 0·046 |
| Study area |  |  |  |
| Initial intervention area | 747 (42·8%) | 2618 (39·9%) | 0·059 |
| Expansion area | 999 (57·2%) | 3946 (60·1%) | 0·059 |
| DHS wealth score (household, at enrolment) | -0·40 (-0·54, -0·13) | -0·37 (-0·54, -0·06) | 0·038 |
| Health centre distance (km) | 7·1 (4·3, 10·4) | 6·5 (4·1, 10·1) | 0·088 |

### S4 Analysis dataset construction

A participant flowchart of our analytical sample is shown in figure S1. We aimed to assess the impact of HSS on premature mortality and therefore, consistent with the WHO definition, restricted the analysis to deaths before age 70. ^5^

The analysis dataset draws on two complementary instruments, collected concurrently by IHOPE at every survey wave: the household roster and the birth histories. For individuals aged 5 years and above at survey we relied exclusively on the household roster, in which every individual residing in the household is enumerated, so that coverage within the household is complete. In the roster, only individuals enumerated at two or more waves accrue positive follow-up time and are included in the survival analysis. The requirement for two contacts is a property of the survey instrument and the prospective study rather than an analytical choice—and it poses a particular challenge for measurement of mortality under age 5. Most deaths under age 5 occur within the first months of life. Consequently, a child who does not survive to a second survey wave never enters the household roster. This introduces two biases. First, deaths are under-ascertained: a child who is born and dies between waves is never recorded in the roster because the roster only records information about individuals who were alive at the previous interview. Second, person-time is under-ascertained at the ages of highest risk, because children enter the household roster only at the wave at which they are first enumerated, and the early postnatal period therefore contributes no observed time. The two biases act in opposite directions on a mortality rate—under-ascertained deaths reduce the numerator, whereas under-ascertained person-time reduces the denominator. We quantified these biases using a birth-cohort based on mother-reported birth histories to inform the construction of our analytical sample.

To this end, we compared under-5 mortality rates between the household roster and the birth-cohort (table S2). The birth cohort followed 4926 children from birth and ascertained 382 deaths over 12 714 child-years, a rate of 30·0 deaths per 1000 child-years. The survival models used 4423 of these children, with 360 deaths over 12 066 child-years. The difference lay entirely in the window between 1 January 2014 and the 2014 baseline survey, which preceded the intervention and which the models excluded: 22 deaths and 648 child-years fell in that window, and 503 children were observed only during that period. A roster-only analysis included 3177 children. The roster provided fewer children because a child enumerated at a single wave accrues no follow-up time, and observation began at a median age of 1·67 years (interquartile range 0·75–3·05) rather than at birth. The roster-only analysis therefore ascertained 36% (136/382) of the deaths but 66% (8334/12 714) of the child-years, and returned a rate of 16·3 deaths per 1000 child-years, 46% below the birth-cohort rate. The resulting rates were 139 (birth-cohort) and 78 (roster) under-5 deaths per 1000 live births, demonstrating that roster-only analysis yields a substantially lower mortality rate. Comparing these results with an external estimate—a population-representative survey of Vatovavy Region carried out in 2023 by the national statistics institute—the under-5 mortality in Ifanadiana was 108 per 1000 live births (95% confidence interval [CI] 86–129), compared to the Madagascar national average of 75 in the 2021 Demographic and Health Survey.^6^ The roster-only estimate of 78 fell below the lower bound of the INSTAT regional survey interval and was indistinguishable from the national average, which would require Ifanadiana to have matched Madagascar as a whole throughout the decade, which is unsupported by any of our previous research. ^2,4^ We therefore relied on birth histories for all children under age 5, censoring the person-time each child contributed at their fifth birthday while the household roster contributed the person-time for all individuals aged 5 years and above.

We also preferred the birth histories because, consistent with standard DHS practice, the IHOPE survey recorded dates of birth and of death more precisely in the birth histories than in the household roster. The household roster records death as a reason for leaving the household, together with the month and year of departure; across the 659 deaths recorded in this way at the 2016–2023 waves, the month was not reported for 42 (6·4%) and the year for 2 (0·3%). The birth histories report the age at death, at a granularity that varies with how long ago the death occurred: across waves, 22·6–25·8% of child deaths were reported in completed days, 35·5–46·2% in completed months, and 29·9–39·3% in completed years. For children under 5, death dates were reconstructed using birth date and age at death. For the analysis, we resolved every date to a single day to avoid losing granular information which we had available for some deaths. For deaths recorded in the household roster, a day was drawn at random within the reported month; where the month was not reported a month was drawn at random within the reported year, and where the year was not reported the year of the survey was used. For deaths recorded in the birth histories, the date of death was obtained by adding the reported age at death to the date of birth, which itself carried a day drawn at random within the reported month of birth. Every resulting date was then constrained to fall between the preceding and the current survey, a window with a median width of 854 days. A date falling outside its window was moved to the nearer end of that window rather than randomly drawn. For instance, if an individual was reported to have died since the previous follow-up and the reported death date fell before the start of the observation window, the death date was moved to the beginning of the window. If the death fell after the end of the window, it was moved to the very end. This affected 0·9% of all individuals in the birth histories and 0·2% of all individuals in the roster.

Despite the advantages of fusing the birth histories and household roster, one remaining disadvantage of the birth history is that a child is recorded only if the mother of that child was alive and resident in the household. Nonetheless, the proportion of mothers retained was high: of the women who gave a birth history at a given wave, between 91·0% and 92·9% were enumerated in the household roster at the following wave across the four transitions. These follow-up statistics were indistinguishable from the follow-up statistics among all adults aged 15–49, which were 90·2–93·5% for men and 90·1–92·5% for women, suggesting no differential attrition of mothers that would compromise birth history completeness. Part of the remainder is the mothers’ own mortality rather than loss to follow-up. We reweighted all population-level statistics using census information to reflect the overall population distribution (see S14), which adjusts for the smaller number of children under age 5 observed.

**Table S2.** Under-5 mortality as measured by the birth cohort and by a roster-only analysis. Each column represents a self-contained analysis, meaning that the two columns cover different, albeit overlapping sets of children. The birth cohort follows every child in the birth histories with a recorded date of birth, from birth or from the start of the study if later, to the earliest of death, the fifth birthday and last contact. The roster analysis includes fewer children, and those which are missed are disproportionately children who died before a second survey wave could enumerate them. The roster-only analysis follows every individual enumerated at two or more waves over the part of that follow-up spent under age 5, using the dates of death recorded in the household roster alone. Both, the birth-cohort and roster analyses, are censored at the fifth birthday, so neither contributes person-time or a death to an older age band.

|  | **Birth cohort** | **Roster-only** |
|---|---|---|
| Children contributing follow-up | 4926 | 3177 |
| Age at start of follow-up (years) | 0·00 (0·00, 1·92) | 1·67 (0·75, 3·05) |
| Child-years observed under age 5 | 12 714 | 8334 |
| Deaths observed under age 5 | 382 | 136 |
| Deaths per 1000 child-years | 30·0 | 16·3 |
| Under-5 deaths per 1000 live births | 139 | 78 |

**Fig. S1.**
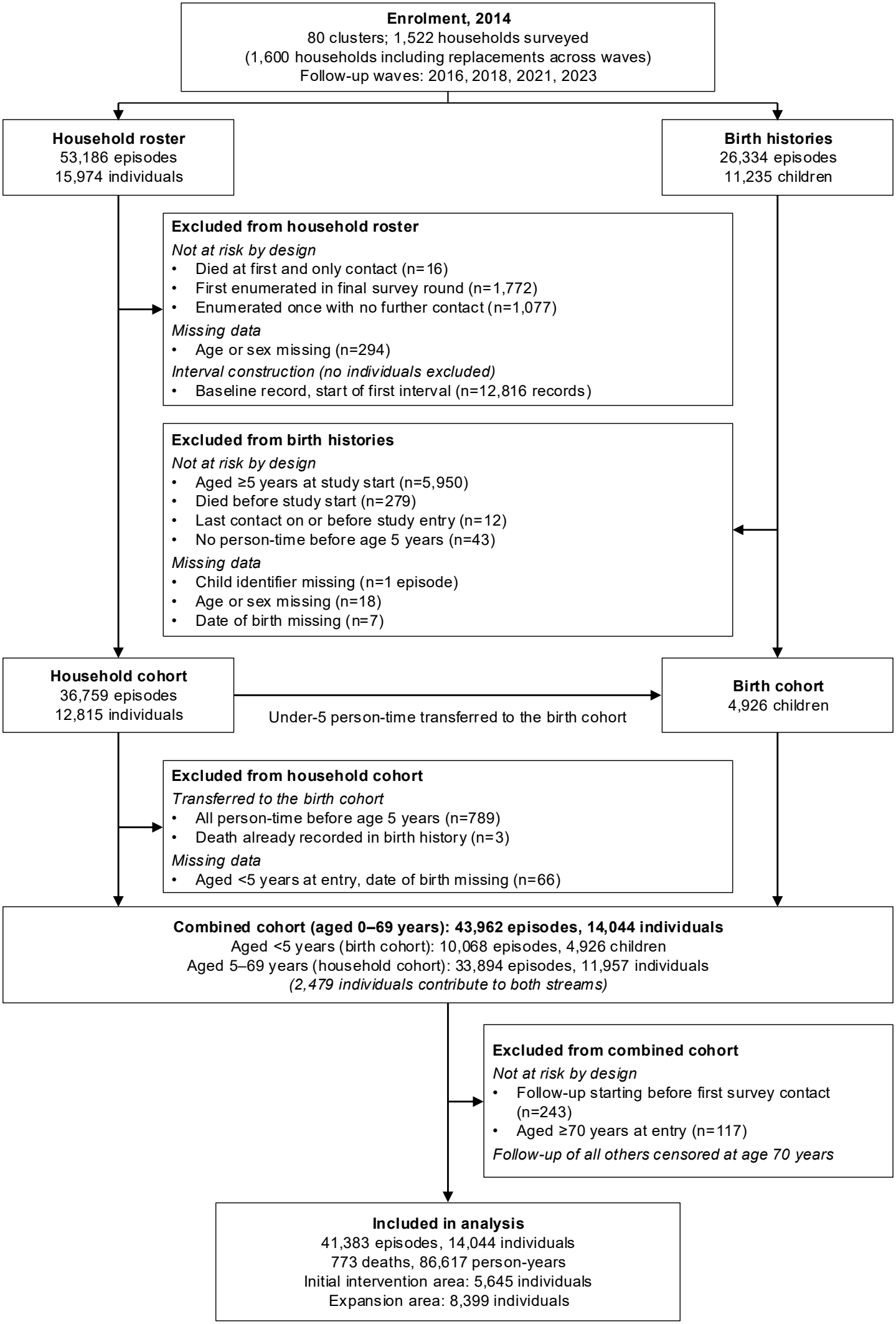
Participant flowchart. This figure illustrates how the data from two survey instruments administered concurrently, the household roster and the birth histories, were combined to obtain the analytical sample. In this figure, an episode refers to an individual’s interval of follow-up within a single survey wave for a single instrument, bounded by consecutive contacts with that household; an individual therefore contributes one episode per wave in which they are observed, and a child who crosses the fifth birthday during follow-up contributes episodes to both the birth cohort and the household cohort. Exclusions are grouped “as not at risk by design”, meaning the individual contributed no person-time under the study’s definitions, and “missing data”. The 14 044 individuals in the combined cohort exceed the sum of the two streams because 2479 individuals contribute to both. Under-5 person-time recorded in the household roster is transferred to the birth cohort so that no child contributes to both age bands at the same age.

### S5 Health system strengthening intervention: full intervention list

The MoPH—NGO partnership interventions targeted all three levels of the public health system—the district hospital, primary health centres, and community health—as well as all of the WHO building blocks of health system strengthening: service delivery, health workforce, health information systems, medicines and supplies, financing, and leadership and governance. ^7^ As our analysis strategy relies on within-district variation in HSS intensity, the HSS index only includes interventions that had documented commune-level variation in rollout timing. Below, we document all interventions that contribute to the HSS index. We also list all interventions that were delivered but lack documented sub-district-level variation; while not included in the HSS index, these interventions were accounted for analytically in our modelling approach.

The HSS index is constructed from 54 distinct interventions across 13 programmes, which enter as 57 rows (table S3). Rows exceed interventions because three interventions—malnutrition support kits, stock management strengthening, and supply chain strengthening—were delivered at both community and health-centre level, and each level carries its own rollout dates and contributes to the index separately. Where an intervention was also delivered at another level as part of a broader programme (e.g., IMCI within community health worker activities), it is not listed again at that level, so the levels of care in the main-text panel can be broader than those in tables S3 and S4. The interventions rolled out between 2014 and 2023 reached a median of 6 of the district’s 13 communes; 11 reached all 13 communes. Five organisations are represented: Pivot (50/57 rows), Pivot with the Fonds d’Intervention pour le Développement (2/57), the World Bank with its Emergency Support to Critical Education, Health and Nutrition Services Project (PAUSENS; 1/57), the United States Agency for International Development (USAID)/Management Sciences for Health (MSH) Mikolo project (2/57), and the USAID/MSH Accessible Continuum of Care and Essential Services Sustained (ACCESS) project delivered through the local NGO Ny Ainga (2/57). Pivot HSS interventions were reconstructed using historical programme data cross-referenced with additional data (e.g. financial records, information in past publications, and supplemental activity-specific records). The dataset was compiled and validated by BR, KEF, and FR. To capture interventions apart from those of the MoPH—NGO partnership, we compiled publicly available information for PAUSENS, ^8,9^ and the USAID ACCESS and Mikolo project. ^10–12^ For the USAID projects, FR contacted past programme staff (Shannon McAfee and Tovo Ranaivomino) for additional documentation. The United Nations Children’s Fund (UNICEF) provided post-disaster relief after Cyclone Batsirai (2022) to the whole region of Vatovavy. This information ^13^ was unfortunately not available at the sub-district level. Therefore, this relief effort was analytically accounted for using wave fixed effects. We note that the cyclone affected the initial intervention area more than the expansion area, meaning that if anything, this event depressed the survival benefits attributed to HSS. The inclusion of these non-Pivot programmes is important for our analysis because it allows for the counterfactual analysis described in S15 which isolates the contribution of Pivot from the health system interventions that would have existed in its absence.

Table S4 lists 20 interventions (23 rows) that had a single district-wide start date rather than commune-level dates and do not enter the index; 19 of the 23 rows are at the district hospital.

**Table S3:**
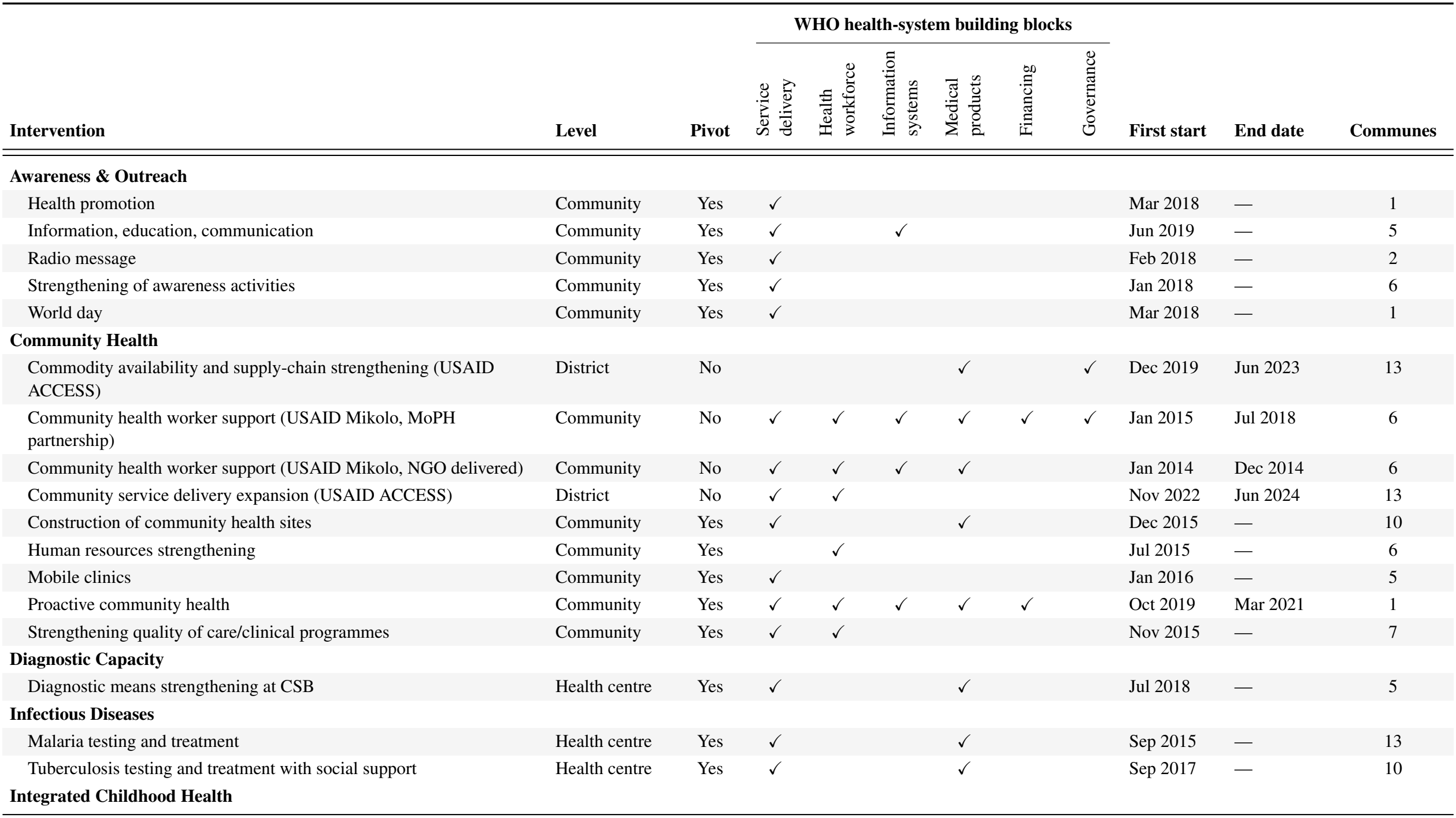
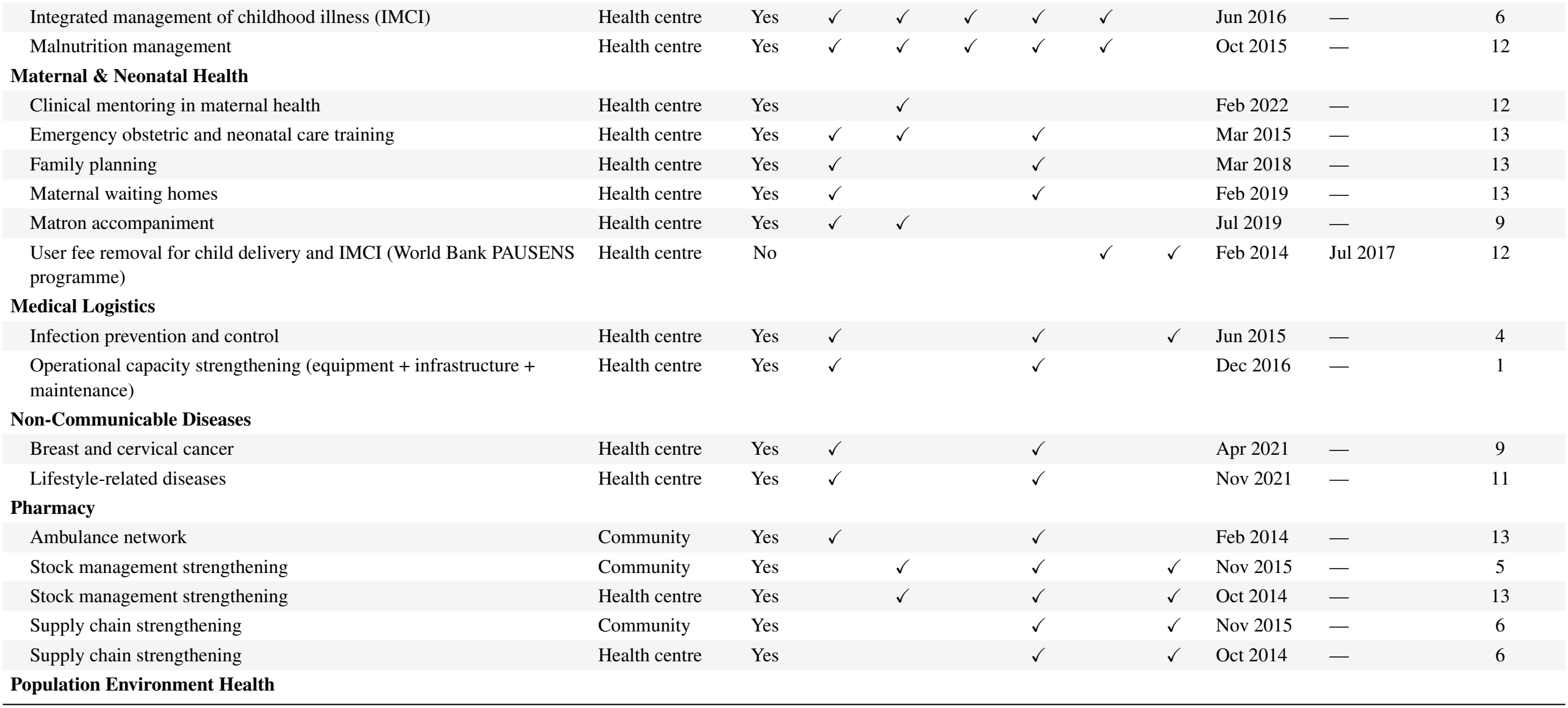
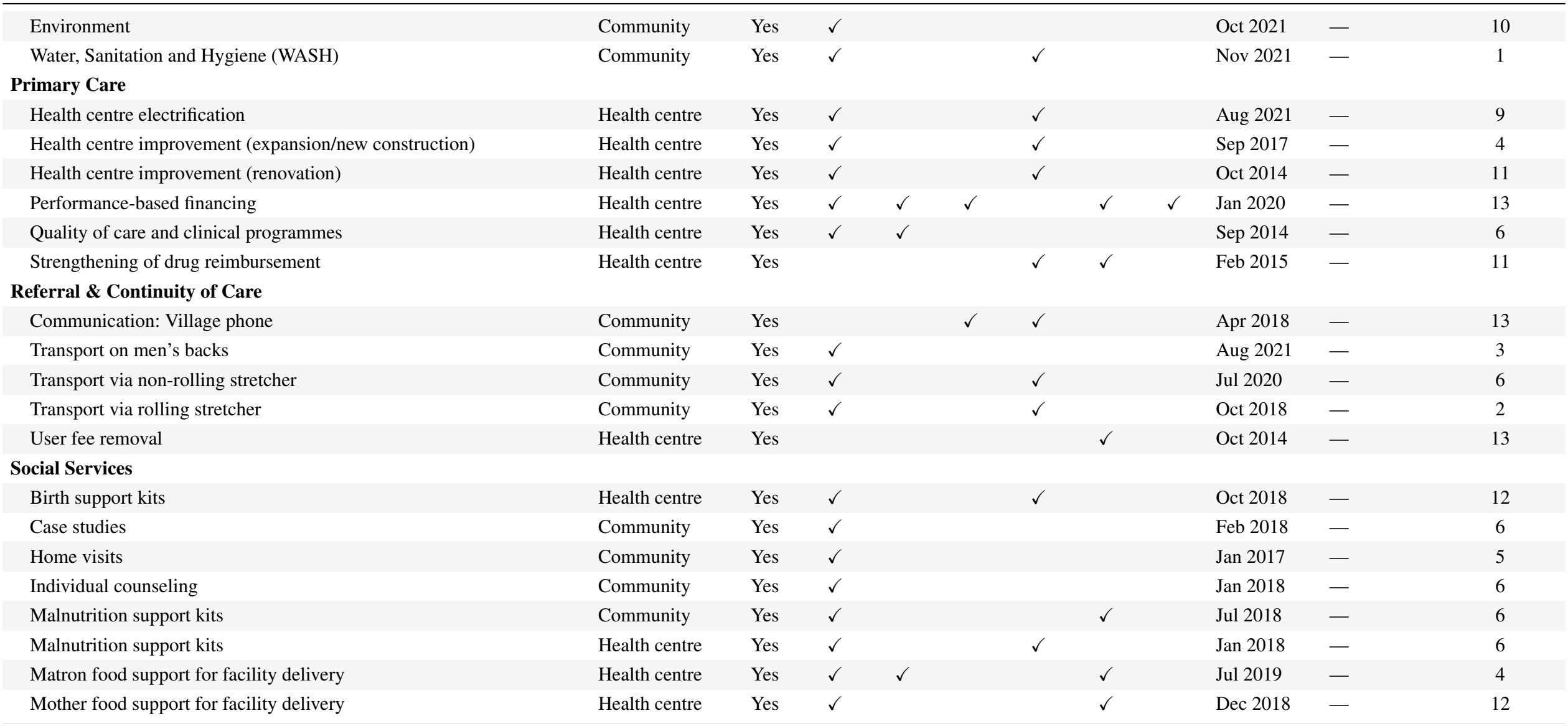
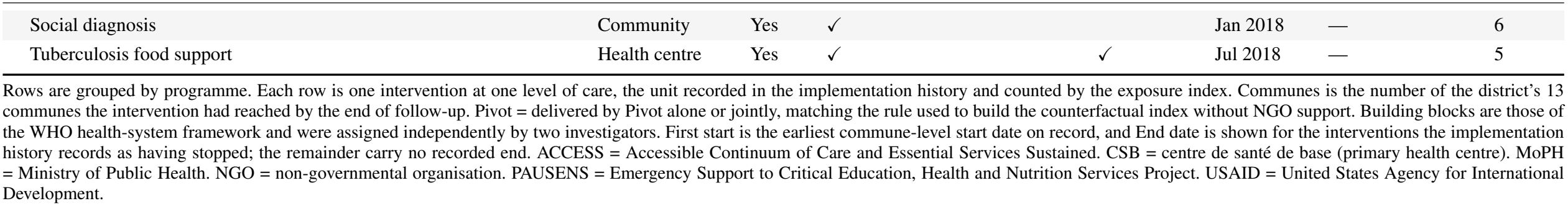
Health system strengthening interventions contributing to the HSS intensity index, by programme, level of care, and WHO health-system building block.

|  |  |  | **WHO health-system building blocks** |  |  |  |  |  |  |  |  |
| **Intervention** | **Level** | **Pivot** | Service delivery | Health workforce | Information systems | Medical products | Financing | Governance | **First start** | **End date** | **Communes** |
|---|---|---|---|---|---|---|---|---|---|---|---|
| **Awareness & Outreach** |  |  |  |  |  |  |  |  |  |  |  |
| Health promotion | Community | Yes | ✓ |  |  |  |  |  | Mar 2018 | — | 1 |
| Information, education, communication | Community | Yes | ✓ |  | ✓ |  |  |  | Jun 2019 | — | 5 |
| Radio message | Community | Yes | ✓ |  |  |  |  |  | Feb 2018 | — | 2 |
| Strengthening of awareness activities | Community | Yes | ✓ |  |  |  |  |  | Jan 2018 | — | 6 |
| World day | Community | Yes | ✓ |  |  |  |  |  | Mar 2018 | — | 1 |
| **Community Health** |  |  |  |  |  |  |  |  |  |  |  |
| Commodity availability and supply-chain strengthening (USAID ACCESS) | District | No |  |  |  | ✓ |  | ✓ | Dec 2019 | Jun 2023 | 13 |
| Community health worker support (USAID Mikolo, MoPH partnership) | Community | No | ✓ | ✓ | ✓ | ✓ | ✓ | ✓ | Jan 2015 | Jul 2018 | 6 |
| Community health worker support (USAID Mikolo, NGO delivered) | Community | No | ✓ | ✓ | ✓ | ✓ |  |  | Jan 2014 | Dec 2014 | 6 |
| Community service delivery expansion (USAID ACCESS) | District | No | ✓ | ✓ |  |  |  |  | Nov 2022 | Jun 2024 | 13 |
| Construction of community health sites | Community | Yes | ✓ |  |  | ✓ |  |  | Dec 2015 | — | 10 |
| Human resources strengthening | Community | Yes |  | ✓ |  |  |  |  | Jul 2015 | — | 6 |
| Mobile clinics | Community | Yes | ✓ |  |  |  |  |  | Jan 2016 | — | 5 |
| Proactive community health | Community | Yes | ✓ | ✓ | ✓ | ✓ | ✓ |  | Oct 2019 | Mar 2021 | 1 |
| Strengthening quality of care/clinical programmes | Community | Yes | ✓ | ✓ |  |  |  |  | Nov 2015 | — | 7 |
| **Diagnostic Capacity** |  |  |  |  |  |  |  |  |  |  |  |
| Diagnostic means strengthening at CSB | Health centre | Yes | ✓ |  |  | ✓ |  |  | Jul 2018 | — | 5 |
| **Infectious Diseases** |  |  |  |  |  |  |  |  |  |  |  |
| Malaria testing and treatment | Health centre | Yes | ✓ |  |  | ✓ |  |  | Sep 2015 | — | 13 |
| Tuberculosis testing and treatment with social support | Health centre | Yes | ✓ |  |  | ✓ |  |  | Sep 2017 | — | 10 |
| **Integrated Childhood Health** |  |  |  |  |  |  |  |  |  |  |  |
| Integrated management of childhood illness (IMCI) | Health centre | Yes | ✓ | ✓ | ✓ | ✓ | ✓ |  | Jun 2016 | — | 6 |
| Malnutrition management | Health centre | Yes | ✓ | ✓ | ✓ | ✓ | ✓ |  | Oct 2015 | — | 12 |
| **Maternal & Neonatal Health** |  |  |  |  |  |  |  |  |  |  |  |
| Clinical mentoring in maternal health | Health centre | Yes |  | ✓ |  |  |  |  | Feb 2022 | — | 12 |
| Emergency obstetric and neonatal care training | Health centre | Yes | ✓ | ✓ |  | ✓ |  |  | Mar 2015 | — | 13 |
| Family planning | Health centre | Yes | ✓ |  |  | ✓ |  |  | Mar 2018 | — | 13 |
| Maternal waiting homes | Health centre | Yes | ✓ |  |  | ✓ |  |  | Feb 2019 | — | 13 |
| Matron accompaniment | Health centre | Yes | ✓ | ✓ |  |  |  |  | Jul 2019 | — | 9 |
| User fee removal for child delivery and IMCI (World Bank PAUSENS programme) | Health centre | No |  |  |  |  | ✓ | ✓ | Feb 2014 | Jul 2017 | 12 |
| **Medical Logistics** |  |  |  |  |  |  |  |  |  |  |  |
| Infection prevention and control | Health centre | Yes | ✓ |  |  | ✓ |  | ✓ | Jun 2015 | — | 4 |
| Operational capacity strengthening (equipment + infrastructure + maintenance) | Health centre | Yes | ✓ |  |  | ✓ |  |  | Dec 2016 | — | 1 |
| **Non-Communicable Diseases** |  |  |  |  |  |  |  |  |  |  |  |
| Breast and cervical cancer | Health centre | Yes | ✓ |  |  | ✓ |  |  | Apr 2021 | — | 9 |
| Lifestyle-related diseases | Health centre | Yes | ✓ |  |  | ✓ |  |  | Nov 2021 | — | 11 |
| **Pharmacy** |  |  |  |  |  |  |  |  |  |  |  |
| Ambulance network | Community | Yes | ✓ |  |  | ✓ |  |  | Feb 2014 | — | 13 |
| Stock management strengthening | Community | Yes |  | ✓ |  | ✓ |  | ✓ | Nov 2015 | — | 5 |
| Stock management strengthening | Health centre | Yes |  | ✓ |  | ✓ |  | ✓ | Oct 2014 | — | 13 |
| Supply chain strengthening | Community | Yes |  |  |  | ✓ |  | ✓ | Nov 2015 | — | 6 |
| Supply chain strengthening | Health centre | Yes |  |  |  | ✓ |  | ✓ | Oct 2014 | — | 6 |
| **Population Environment Health** |  |  |  |  |  |  |  |  |  |  |  |
| Environment | Community | Yes | ✓ |  |  |  |  |  | Oct 2021 | — | 10 |
| Water, Sanitation and Hygiene (WASH) | Community | Yes | ✓ |  |  | ✓ |  |  | Nov 2021 | — | 1 |
| **Primary Care** |  |  |  |  |  |  |  |  |  |  |  |
| Health centre electrification | Health centre | Yes | ✓ |  |  | ✓ |  |  | Aug 2021 | — | 9 |
| Health centre improvement (expansion/new construction) | Health centre | Yes | ✓ |  |  | ✓ |  |  | Sep 2017 | — | 4 |
| Health centre improvement (renovation) | Health centre | Yes | ✓ |  |  | ✓ |  |  | Oct 2014 | — | 11 |
| Performance-based financing | Health centre | Yes | ✓ | ✓ | ✓ |  | ✓ | ✓ | Jan 2020 | — | 13 |
| Quality of care and clinical programmes | Health centre | Yes | ✓ | ✓ |  |  |  |  | Sep 2014 | — | 6 |
| Strengthening of drug reimbursement | Health centre | Yes |  |  |  | ✓ | ✓ |  | Feb 2015 | — | 11 |
| **Referral & Continuity of Care** |  |  |  |  |  |  |  |  |  |  |  |
| Communication: Village phone | Community | Yes |  |  | ✓ | ✓ |  |  | Apr 2018 | — | 13 |
| Transport on men’s backs | Community | Yes | ✓ |  |  |  |  |  | Aug 2021 | — | 3 |
| Transport via non-rolling stretcher | Community | Yes | ✓ |  |  | ✓ |  |  | Jul 2020 | — | 6 |
| Transport via rolling stretcher | Community | Yes | ✓ |  |  | ✓ |  |  | Oct 2018 | — | 2 |
| User fee removal | Health centre | Yes |  |  |  |  | ✓ |  | Oct 2014 | — | 13 |
| **Social Services** |  |  |  |  |  |  |  |  |  |  |  |
| Birth support kits | Health centre | Yes | ✓ |  |  | ✓ |  |  | Oct 2018 | — | 12 |
| Case studies | Community | Yes | ✓ |  |  |  |  |  | Feb 2018 | — | 6 |
| Home visits | Community | Yes | ✓ |  |  |  |  |  | Jan 2017 | — | 5 |
| Individual counseling | Community | Yes | ✓ |  |  |  |  |  | Jan 2018 | — | 6 |
| Malnutrition support kits | Community | Yes | ✓ |  |  |  | ✓ |  | Jul 2018 | — | 6 |
| Malnutrition support kits | Health centre | Yes | ✓ |  |  | ✓ |  |  | Jan 2018 | — | 6 |
| Matron food support for facility delivery | Health centre | Yes | ✓ | ✓ |  |  | ✓ |  | Jul 2019 | — | 4 |
| Mother food support for facility delivery | Health centre | Yes | ✓ |  |  |  | ✓ |  | Dec 2018 | — | 12 |
| Social diagnosis | Community | Yes | ✓ |  |  |  |  |  | Jan 2018 | — | 6 |
| Tuberculosis food support | Health centre | Yes | ✓ |  |  |  | ✓ |  | Jul 2018 | — | 5 |

Rows are grouped by programme. Each row is one intervention at one level of care, the unit recorded in the implementation history and counted by the exposure index. Communes is the number of the district’s 13 communes the intervention had reached by the end of follow-up. Pivot = delivered by Pivot alone or jointly, matching the rule used to build the counterfactual index without NGO support. Building blocks are those of the WHO health-system framework and were assigned independently by two investigators. First start is the earliest commune-level start date on record, and End date is shown for the interventions the implementation history records as having stopped; the remainder carry no recorded end. ACCESS = Accessible Continuum of Care and Essential Services Sustained. CSB = centre de santé de base (primary health centre). MoPH = Ministry of Public Health. NGO = non-governmental organisation. PAUSENS = Emergency Support to Critical Education, Health and Nutrition Services Project. USAID = United States Agency for International Development.

**Table S4:** Health system strengthening interventions delivered without commune-level variation in rollout, which do not enter the HSS intensity index.

|  |  |  | **WHO health-system building blocks** |  |  |  |  |  |  |  |
| **Intervention** | **Level** | **Pivot** | Service delivery | Health workforce | Information systems | Medical products | Financing | Governance | **First start** | **End date** |
|---|---|---|---|---|---|---|---|---|---|---|
| **Awareness & Outreach** |  |  |  |  |  |  |  |  |  |  |
| Strengthening of awareness activities | Hospital | Yes | ✓ |  |  |  |  |  | Apr 2016 | — |
| **Diagnostic Capacity** |  |  |  |  |  |  |  |  |  |  |
| Imaging services strengthening | Hospital | Yes | ✓ |  |  | ✓ |  |  | Dec 2016 | — |
| Laboratory strengthening | Hospital | Yes | ✓ |  |  | ✓ |  |  | Jul 2016 | — |
| **Hospital Care** |  |  |  |  |  |  |  |  |  |  |
| Facility renovations (paediatrics, infectious diseases, neonatal unit) | Hospital | Yes | ✓ |  |  | ✓ |  |  | Dec 2019 | — |
| Human resources strengthening | Hospital | Yes |  | ✓ |  |  |  |  | Sep 2015 | — |
| Specialised services strengthening | Hospital | Yes | ✓ | ✓ |  | ✓ |  |  | Jul 2019 | — |
| Strengthening quality of care and clinical programmes | Hospital | Yes | ✓ | ✓ |  |  |  |  | Oct 2018 | — |
| **Infectious Diseases** |  |  |  |  |  |  |  |  |  |  |
| Antibiotic resistance | Hospital | Yes | ✓ |  |  | ✓ |  |  | Jul 2017 | — |
| COVID-19 | District | Yes | ✓ |  |  | ✓ |  |  | Mar 2020 | Sep 2022 |
| COVID-19 | Hospital | Yes | ✓ |  | ✓ | ✓ |  |  | Mar 2020 | Sep 2022 |
| HIV testing and treatment | Hospital | Yes | ✓ |  |  | ✓ |  |  | Jan 2020 | — |
| Hepatitis B testing and treatment | Hospital | Yes | ✓ |  |  | ✓ |  |  | Jul 2022 | — |
| **Medical Logistics** |  |  |  |  |  |  |  |  |  |  |
| Risk and disaster management | District | Yes |  |  |  |  |  | ✓ | Jan 2020 | — |
| Risk and disaster management | Hospital | Yes |  |  |  |  |  | ✓ | Jul 2019 | — |
| **Pharmacy** |  |  |  |  |  |  |  |  |  |  |
| Stock management strengthening | District | Yes |  | ✓ |  | ✓ |  | ✓ | Oct 2014 | — |
| Stock management strengthening | Hospital | Yes |  | ✓ |  | ✓ |  | ✓ | Oct 2017 | — |
| Supply chain strengthening | Hospital | Yes |  |  |  | ✓ |  | ✓ | Oct 2017 | — |
| **Referral & Continuity of Care** |  |  |  |  |  |  |  |  |  |  |
| Project to strengthen care for patients referred outside the district | Hospital | Yes | ✓ |  |  |  | ✓ |  | Feb 2014 | — |
| Strengthening of input management in the ambulance | Hospital | Yes | ✓ | ✓ |  | ✓ |  |  | Jul 2018 | — |
| User fee removal | Hospital | Yes |  |  |  |  | ✓ |  | Feb 2014 | — |
| **Social Services** |  |  |  |  |  |  |  |  |  |  |
| Financial support for patients and caregivers (incl. for transport) | Hospital | Yes |  |  |  |  | ✓ |  | Mar 2015 | — |
| HIV food support | Health centre | Yes | ✓ |  |  |  | ✓ |  | Nov 2021 | — |
| Material and food support for patients and caregivers | Hospital | Yes | ✓ |  |  |  | ✓ |  | Jan 2016 | — |

Rows are grouped by programme. These interventions were delivered during the study period but carry a single district-wide start date rather than commune-level dates, and so contribute no within-district variation to the HSS intensity index. Their effects act on the whole district at once and are absorbed by the wave fixed effects described in the model specification. First start is the recorded district hospital or district-level start date. Columns are otherwise as in the preceding table.

### S6 Construction of the HSS intensity index

We captured exposure to HSS interventions by constructing a time-varying, multidimensional HSS intensity variable of commune-level variation in intervention rollout. The logic of the index closely resembles the structure of the composite coverage index by Barros and colleagues, ^14^ where indicators are expressed as percentages ranging from 0 to 100, averaged within their respective domains, and then combined across domains using equal weights. Instead of Barros’s demand-side coverage indices built from population coverage proportions, the elements of our HSS index are counts of active health-system interventions. Intervention counts within each domain—i.e., each of the WHO health system building blocks—were expressed on a scale from 0 to 100 and then averaged with equal weighting. The six building blocks are: service delivery; health workforce; health information systems; medical products, vaccines and technologies; health-system financing; and leadership and governance. ^7^ Each intervention was treated as binary, with a start date (month and year), drawn from Pivot intervention records and from records of parallel interventions by other organisations active in the district since 2014 (see above). Two investigators with relevant historical implementation knowledge (MHB, KEF) independently assigned each intervention to one or more building blocks, with disagreements resolved through discussion. Within each block, the number of active interventions was assigned to each individual as their building-block exposure intensity, expressed as a percentage of the highest value observed for that block anywhere in the district. All six blocks were equally weighted to give the overall index, with each block contributing one-sixth of the composite regardless of the number of interventions per block.

#### Formal HSS index definition

The HSS index can be defined more formally as follows, where *h* denotes a household, *c* a commune, *w* a survey wave and *t* calendar time; *b* denotes one of the six WHO building blocks and *i* an individual intervention. *c*(*h*) is the commune in which household *h* lives, and *t_h,w_* the date on which that household was surveyed in wave *w*. *I_b,c_* is the set of interventions assigned to block *b* that were introduced in commune *c*, and *s_i,c_* is the date on which intervention *i* started in commune *c*.

Exposure is assessed over a look-back window of two years, *L*. Each intervention contributes relative to the proportion of time within *L* for which it was active; this share is written as *π_i,c,t_* and takes values between 0 and 1. Consequently, an intervention introduced two or more years before the survey contributes in full (*π* = 1); one introduced part-way through the window contributes the fraction of the window it covered.

The HSS intensity *E* that an individual in a given household, surveyed at time *t*, experiences can then be written as follows:

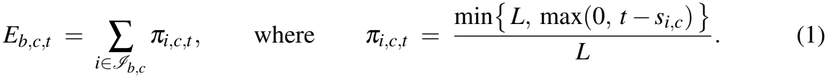

*E_b,c,t_* represents a two-year moving average of intervention activity and is measured in units of interventions running for the whole window—a commune with the equivalent of two and a half full-window interventions in a block scores 2·5. Thus, a commune with more, or longer-established, interventions scores higher. Because blocks differ in how many interventions are assigned to them, each block is rescaled by the highest exposure observed for that block anywhere in the study, written *M_b_*:

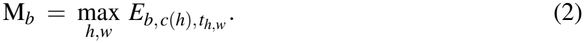

Owing to this scaling, the maximum within each dimension *b* is defined relative to the highest exposure observed anywhere in the district over the study period. The six rescaled blocks are then averaged with equal weights to yield the overall index:

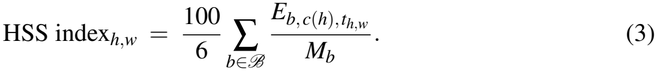

Every individual takes the value of their household, as all household members were surveyed at the same time *t*. The HSS index therefore varies solely by commune of residence and date of interview. Equation (3) yields a value between 0 and 100, reaching 100 only if every block simultaneously attains the highest observed exposure value. Effects are reported per 10-percentage-point increase in the index.

We constructed the counterfactual HSS index using the same method as for the main index. The only difference is that in the index without NGO support by Pivot, *I_b,c_* is restricted to interventions implemented without NGO involvement, whereas the denominator *M_b_* remains the same as in equation (3). Thus, counterfactual intensity represents intensity relative to the HSS intensity that would have been observed if all HSS interventions (MoPH—NGO partnership and non-NGO supported interventions) had been present.

We assigned a fixed window, *L*, of two years because it captures exposure within the wave-specific follow-up period, as surveys were approximately two years apart. This method was preferred over assignment at the start of each inter-wave interval because the latter would have introduced bias arising from variation in interval length across waves, in particular the three-year interval between the 2018 and 2021 waves.

We assessed the robustness of our results to our method of constructing the HSS index by reporting a sensitivity analysis in which we used a simplified HSS index where all interventions are summed, regardless of building block, and min–max scaled to 0–100. We note that because of simultaneous rollout of interventions across communes, the HSS index is not particularly sensitive to different weightings and constructions; for instance, the main HSS index and the simplified HSS index remain strongly correlated (Pearson’s *ρ* = 0*·*99).

### S7 Descriptive mortality analyses

We descriptively compared trends in all-cause mortality between the initial intervention area and the expansion area between 2014 and 2023. We calculated crude cumulative mortality incidence rate and age-specific mortality rates per 1000 person-years separately for the two areas. All estimates were derived using cluster bootstrap methods with 1000 replicates, resampling at the individual level to account for repeated observations within individuals across waves, with person-time and deaths attributed to the age group in which each individual was observed at the time of contribution.

We also report Kaplan–Meier survival curves by area, stratified by age band and by survey wave (figure S2). Stratification by wave is required because individuals appear across multiple waves; pooling them across waves to obtain a single Kaplan-Meier estimate would violate the independence the estimator assumes. Within a wave, each person contributes at most one episode per instrument, the risk set is individuals rather than episodes, and the counts printed in each panel describe the population the curve is estimated from. Time is measured from the opening of each person’s wave window rather than on a calendar, which for most episodes is the household’s preceding survey. Survival is shown separately for children under age 5 and for individuals aged 5–69 because the two bands are ascertained by different instruments, the birth histories and the household roster respectively, as described in S4.

During follow-up, the age-standardised mortality rate was 35·9% (24·5–45·4) lower in the initial intervention area (7·5 [95% CI 6·5–8·6] deaths per 1000 person-years) than in the expansion area (11·7 [10·7–12·7]), a difference of 4·2 (2·7–5·6) deaths per 1000 person-years (figure 2C–D). The largest difference among age groups was in children under 5, at 44·7% (29·5–55·8); differences at ages 5–69 were smaller and less certain, ranging from 14·2% (*−*46·0 to 53·2) at ages 50–59 to 33·1% (*−*1·3 to 58·1) at ages 5–14. Kaplan–Meier curves showed that survival was persistently higher in the initial intervention area for children under 5 (figure S2).

These descriptive analyses do not account for sociodemographic confounding or for the expansion of the HSS intervention across time and space, and serve as crude descriptions, but are not estimates of intervention effects. The two areas differ by construction in remoteness and in the characteristics that determined the order of rollout, and the curves are unadjusted for commune, household wealth and age structure. The estimand of the main analysis is the dose-response relation described in S9.

**Fig. S2.**
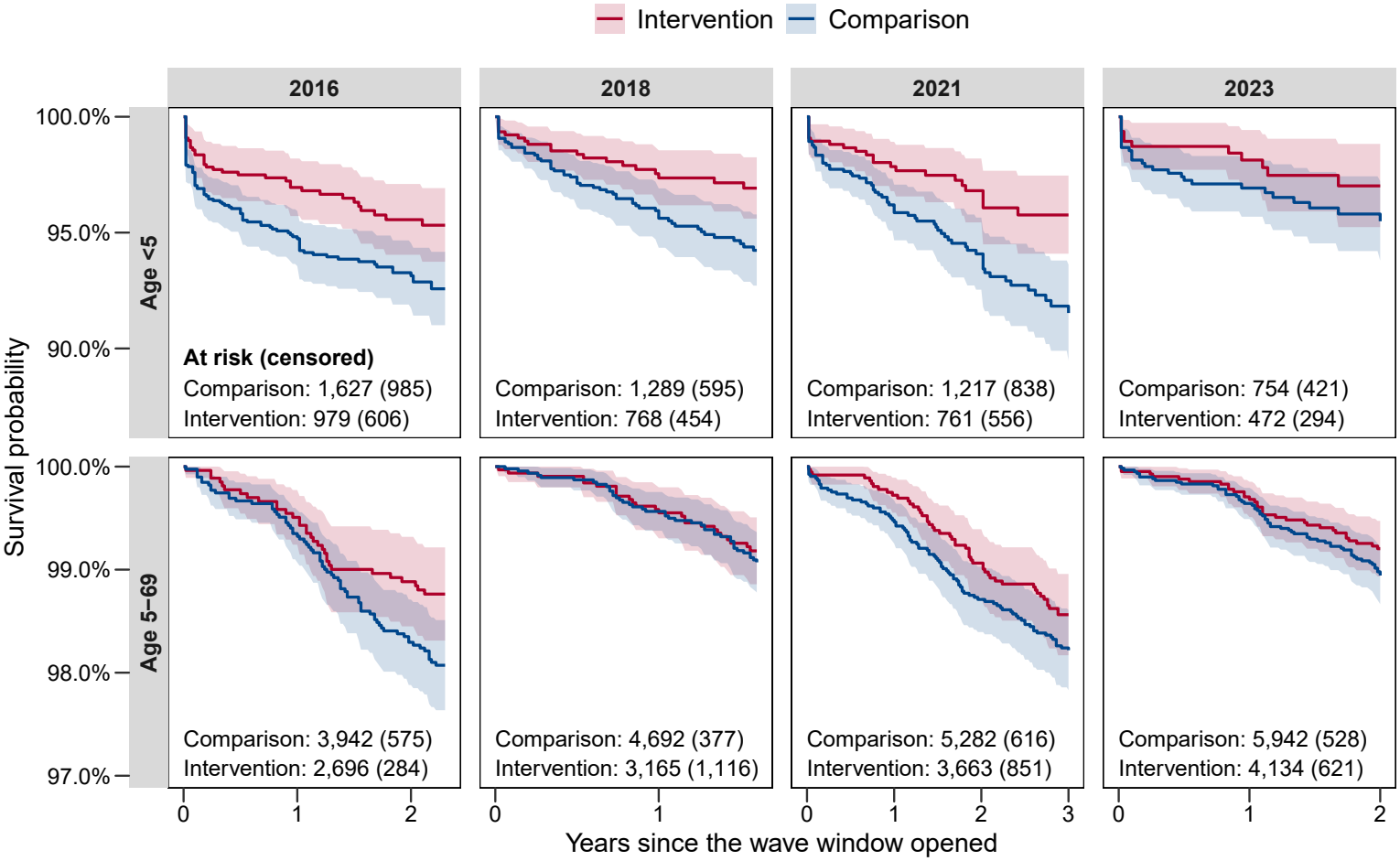
Kaplan–Meier survival curves by area, age group and survey wave. Survival in the initial intervention area (red) and the expansion area (blue), with 95% confidence intervals. Rows are age bands, with under-5 mortality ascertained from the birth histories and mortality in ages 5–69 from the household roster; the vertical scale differs between the two rows. Each survey wave is represented as a separate column, with time on the x-axis running from the opening of each individual’s wave window, which for most episodes is the household’s preceding survey to the survey date. Counts within each panel are the individuals at risk at the opening of the window, with the number censored before the truncation time in parentheses. Curves are unadjusted and are not estimates of intervention effect.

### S8 Covariates included in the main model

The following covariates were included in the fully adjusted model.

#### Age

Age was assigned at entry to each episode and entered the model as a five-level age group (*<*5, 5–14, 15–49, 50–59, and 60–69 years), together with a standardised continuous age at entry within each group. Episodes spanning the fifth birthday were an exception: under-5 person-time was drawn exclusively from the birth history rather than the household roster. A roster episode crossing age 5 contributed only to the 5–14 group, and the under-5 group was assembled from the birth cohort with exit at the exact fifth birthday.

The first three age groups (*<*5, 5–14, 15–49) follow established conventions. Mortality before age 5 is the indicator specified in Sustainable Development Goal 3·2 and reported by the UN Inter-agency Group for Child Mortality Estimation (UN IGME), which also reports mortality at ages 5–14 as a separate indicator.^15–17^ The 15–49 group corresponds to the WHO definition of reproductive age and to the eligible respondent age range of the Demographic and Health Surveys. ^18,19^ The age split between *<*5 and 5–14 also ensures that age boundaries are consistent with the instrument split between birth history and roster.

The division of older adults at age 60 was informed by the descriptive age-specific mortality rates rather than by convention. Mortality rose from 12·0 deaths per 1000 person-years at ages 50–59 to 30·4 at ages 60–69, a roughly 2·5-fold increase across adjacent decades, and a single 50–69 group would have required one hazard shape to span that gradient. Fitting the two groups separately, each with its own Weibull shape parameter, gave a closer fit to the observed rates in both.

#### Sex

Sex was coded as binary (female or male).

#### Household socioeconomic status

We used principal component analysis following standard DHS methods, recalculated at each survey wave, to generate a time-varying continuous household wealth variable as our measure of socioeconomic status. ^20,21^ In the 2014 wave, the variable has a mean of zero and a standard deviation of 1, as is convention in the DHS wealth index, with all other values calculated relative to baseline wealth.

#### Wave fixed effects

We used wave fixed effects to absorb district-level variation that could influence mortality, including secular change, district-wide interventions, and mortality shocks such as COVID-19.

#### Timing within wave

We accounted for the timing of each household survey relative to the mean start date of its own wave. This term adjusts for administrative variation in follow-up length, and for possible confounding arising from correlation between survey timing and commune characteristics, such as more accessible communes being surveyed earlier.

#### Commune fixed effects

We used commune fixed effects to account for time-invariant commune-level confounding, such as baseline differences in mortality, wealth, or road infrastructure.

#### Random intercepts

We used household-level random intercepts to account for shared time-invariant factors within households. Sampling-cluster intercepts were not included in the main model; adding them left the estimate practically unchanged (S13).

### S9 Statistical analysis

#### Model specification

Survival time was modelled with a Bayesian accelerated failure time (AFT) model using household survey weights. Here, *T_i,h,c,w_* denotes the survival time of individual *i* in household *h* and commune *c* at wave *w*. Our main model followed the following structure:

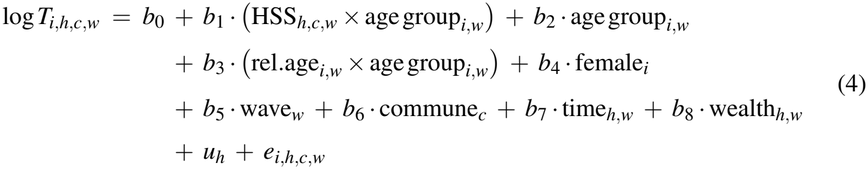

where HSS*_h,c,w_* is the health system strengthening index (0–100; equation (3)), age group*_i,w_* the age group of individual *i* at wave *w*, female*_i_* an indicator for sex, time*_h,w_* the within-wave timing term, and wealth*_h,w_* the household wealth score. The term *b*_1_ *·* (HSS*_h,c,w_ ×* age group*_i,w_*) is the age-specific intervention effect and is the primary estimand; exp(10 *b*_1_) is the survival time ratio per 10-percentage-point increase in the index. rel.age*_i,w_* is relative age within age group: age at entry, centred and scaled to unit variance separately within each age group, so that it takes the value 0 for an individual of average age for their group and *±*1 for one standard deviation above or below it. This relative age *×* age group interaction allows for flexible modelling of mortality hazards across age groups. For instance, within children under-5 the risk of dying may be elevated shortly after birth, meaning that low relative age confers high risk, whereas in the older age groups, low relative age may confer survival benefits due to lesser risks of age-related mortality. Age group, wave and commune are categorical. Thus *b*_1_, *b*_2_, *b*_3_, *b*_5_ and *b*_6_ each denote a set of coefficients rather than a single value. The terms *b*_2_, *b*_5_ and *b*_6_ have one coefficient for every level other than the reference; ages 15–49 are the reference age group. The model has no main effect of HSS or relative age, so *b*_1_ and *b*_3_ each comprise five coefficients, one for every age group including 15–49, and each coefficient of *b*_1_ is the HSS effect within one age group.

The terms *b*_5_ *·* wave*_w_* and *b*_6_ *·* commune*_c_* are wave and commune fixed effects; *u_h_* is a household random intercept, normally distributed about zero with an estimated standard deviation; and *e_i,h,c,w_* denotes the error term.

#### Model implementation

Bayesian AFT models were fitted with the brms package in R (version 4.4.2). ^22,23^ The Weibull distribution was selected from the Weibull, log-normal, exponential, and gamma families by expected log predictive density under leave-one-out cross-validation. ^24^ The shape parameter was modelled as a function of age group, so that each age band has its own hazard shape across follow-up time.

#### Priors

Model priors are shown in table S5. Priors were specified explicitly rather than left at package defaults, and are sceptical rather than weakly informative: they are centred on no effect and strong enough to shrink the exposure estimate materially towards it. Because the model is fitted on the log scale, a Normal(0, 0*·*5) prior on a regression coefficient corresponds to a survival time ratio (STR) between 0·38 and 2·66 with 95% probability. The HSS coefficients *b*_1_ are per index point, so their Normal(0, 0*·*005) prior places the same range on a change across the full 0–100 index (0·91 to 1·10 per 10-percentage-point increase), allowing for large effects of HSS while regularising estimates in sparsely populated strata. Wave coefficients were given a wider Normal(0, 1) prior to absorb district-wide secular changes. All coefficient priors are centred on zero, which shrinks estimates towards the null and makes reported effects conservative. Appendix pp 23–25 quantifies that shrinkage: on the coefficient scale, the prior on the age-specific exposure terms halves the estimate the data alone would give.

**Table S5.**
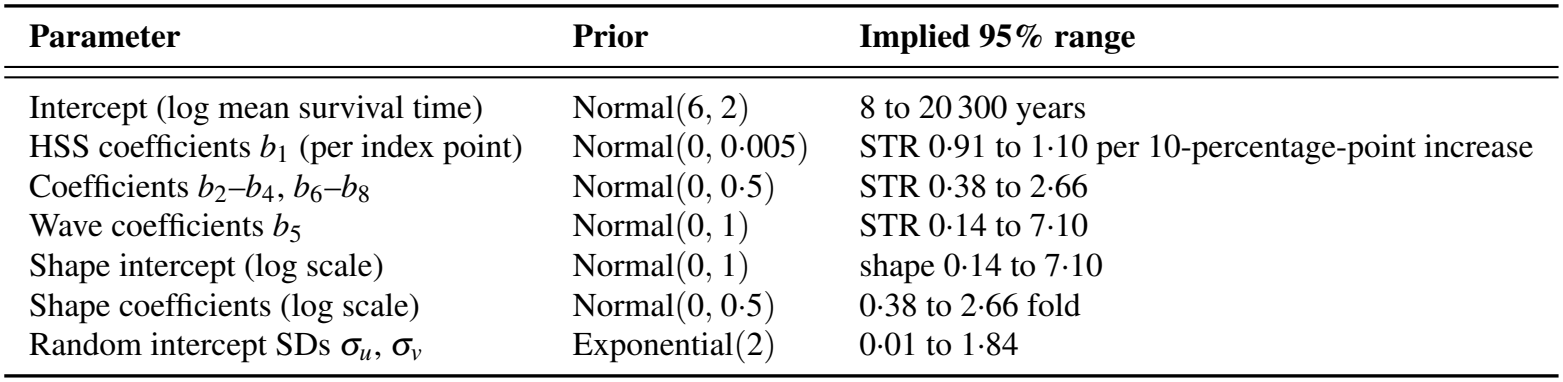
Priors for model parameters. STR = survival time ratio. SD = standard deviation.

| **Parameter** | **Prior** | **Implied 95% range** |
|---|---|---|
| Intercept (log mean survival time) | Normal(6, 2) | 8 to 20 300 years |
| HSS coefficients *b*<sub>1</sub> (per index point) | Normal(0, 0·005) | STR 0·91 to 1·10 per 10-percentage-point increase |
| Coefficients *b*<sub>2</sub>–*b*<sub>4</sub>, *b*<sub>6</sub>–*b*<sub>8</sub> | Normal(0, 0·5) | STR 0·38 to 2·66 |
| Wave coefficients *b*<sub>5</sub> | Normal(0, 1) | STR 0·14 to 7·10 |
| Shape intercept (log scale) | Normal(0, 1) | shape 0·14 to 7·10 |
| Shape coefficients (log scale) | Normal(0, 0·5) | 0·38 to 2·66 fold |
| Random intercept SDs *σ<sub>u</sub>*, *σ<sub>v</sub>* | Exponential(2) | 0·01 to 1·84 |

#### Sampling and convergence

Models were estimated using Hamiltonian Monte Carlo via the No-U-Turn Sampler ^25^ with four chains of 2000 iterations each, the first 1000 discarded as warm-up, giving 4000 post-warm-up draws. No divergent transitions occurred and no iteration reached the maximum tree depth. All potential scale reduction factors were below 1·01 (maximum 1·005), and the minimum bulk and tail effective sample sizes across all parameters were 1522 and 1956 respectively, the former for the household-level standard deviation. Model fit was compared across distributional families using Pareto-smoothed importance sampling leave-one-out cross-validation, with Pareto *k <* 0*·*7 for all observations.

#### From survival times to mortality rates

The AFT model estimates expected survival time rather than a mortality rate. The rates, scenario contrasts and deaths averted reported in the main text were therefore derived from the fitted model in three steps.

First, the posterior expectation of survival time, *µ_j_*, was obtained for every episode *j* and every retained posterior draw. Predictions were made on the episodes the model was fitted to, and each carries its own commune, wave, age group, wealth and random effects.

Second, each expected survival time was converted to a probability of death over the follow-up length of that episode, *t _j_*. Under the Weibull model *S*(*t*) = exp*{−*(*t/λ*)*^k^}*, and because brms parameterises the mean rather than the scale, *λ_j_* = *µ_j_/*Γ(1 + 1*/k_a_*), where *k_a_* is the shape parameter for age group *a*. Death probabilities were then aggregated over survey-weighted person-time within age group *a* and wave *w*:

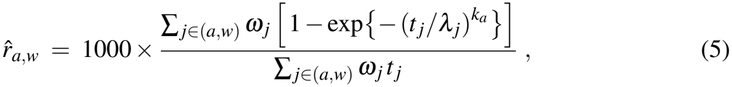

where *ω_j_* is the household survey weight. Rates were formed by age group because both the exposure effect and the shape parameter vary by age group, and by wave because HSS intensity rose over time.

Third, the same episodes were predicted a second time with the HSS index replaced by the counterfactual index without NGO support described in S6, giving 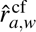 alongside 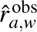 within the same draw. Because every episode carries its own commune and wave, substituting the index column gives each episode its own exposure contrast. The resulting rate differences enter the cost-effectiveness calculation of S15 through equation (9).

#### Prediction at the population average rather than the median household

Predictions retained the household random intercepts rather than setting them to zero. As the probability of death is convex in the random intercept on this scale, predictions at the median household would yield biased estimates. The population-average rate exceeds the rate for the

median household by approximately exp(*k*^2^*σ* ^2^*/*2); with *σ* = 0*·*89 and *k* = 0*·*52 in the under-5 band, that factor is 1·11. Overall, predicting at the median household would understate deaths averted by about 13%. We therefore used individual-level predictions with household random intercepts for all further analyses that include deaths averted, including the cost-effectiveness

analysis.

#### Paired draws

Observed and counterfactual predictions used the same posterior draws, and the contrast was taken within each draw. The shared information across the two scenarios—age effects, commune effects, wealth, the shape parameter and the random intercepts—therefore cancels, and the credible interval reflects uncertainty in the exposure contrast alone; drawing the two scenarios independently would leave all of that shared uncertainty in the interval. For the same reason, all totals were summed within draw before any quantile was taken, as summing per-cell intervals would assume that every age group and wave reaches its extreme simultaneously.

#### Allocation of population person-years

Rates were estimated by age group and wave, whereas the population denominator described in S15 is by age group and calendar year. Each calendar year was therefore apportioned to wave windows in proportion to the number of days of overlap, so that a year straddling a boundary is split between waves rather than forced onto one. Days rather than months were used because consecutive windows are separated by a few days, and rounding to months double-counts the boundary month. The wave windows span 110 of the 120 calendar months between 2014 and 2023: January to April 2014 precedes the first window, and July to December 2023 follows the last survey. No exposure was measured in those months and consequently no averted deaths were attributed to HSS.

### S10 Full model results and dose-response relationship

Figure S3 shows all covariates included in the fully adjusted model specified in equation (4). Survival was substantially lower in children under 5 than in adults aged 15–49, as expected in a setting with high child mortality. Children under 5 reached 2% cumulative mortality in 0·13 (95% credible interval [CrI] 0·09 to 0·18) of the time taken by adults aged 15–49, and adults aged 60–69 in 0·10 (95% CrI 0·05 to 0·18). Reporting the age contrasts in this form is necessary because the Weibull shape parameter varies by age band: the shape parameter and the regression coefficient have to be combined before two bands can be compared. Despite their higher overall mortality, children under 5 gained the most from HSS intensity: each 10-percentage-point increase in the index was associated with a 12% longer survival time in this age group (survival time ratio 1·12, 95% CrI 1·04 to 1·20), while the credible intervals for all older age groups crossed the null. Survival did not differ substantially by sex, though the point estimate favoured women (STR 1·18, 95% CrI 0·97 to 1·42). Wealthier households had slightly higher survival (STR 1·13 per unit of the wealth score, 95% CrI 1·01 to 1·28). Survival times were shorter for individuals whose episodes opened later within a survey wave (STR 0·64 per year, 95% CrI 0·52 to 0·77), which follows from the shorter remaining observation window rather than from any difference in risk. Most commune fixed effects had credible intervals that crossed the null.

Figure S4 shows modelled two-year survival across the observed range of HSS intensity. The gap between children under 5 and individuals aged 5–69 narrowed from 3·5 percentage points at the lowest observed intensity to 1·5 points at the highest; survival in children under 5 rose from 95·7% to 97·5%, while survival at ages 5–69 was essentially unchanged, at 99·2% and 99·0% respectively. The narrowing is therefore driven entirely by the youngest band, and is the same dose-response relation reported in the main text.

**Fig. S3.**
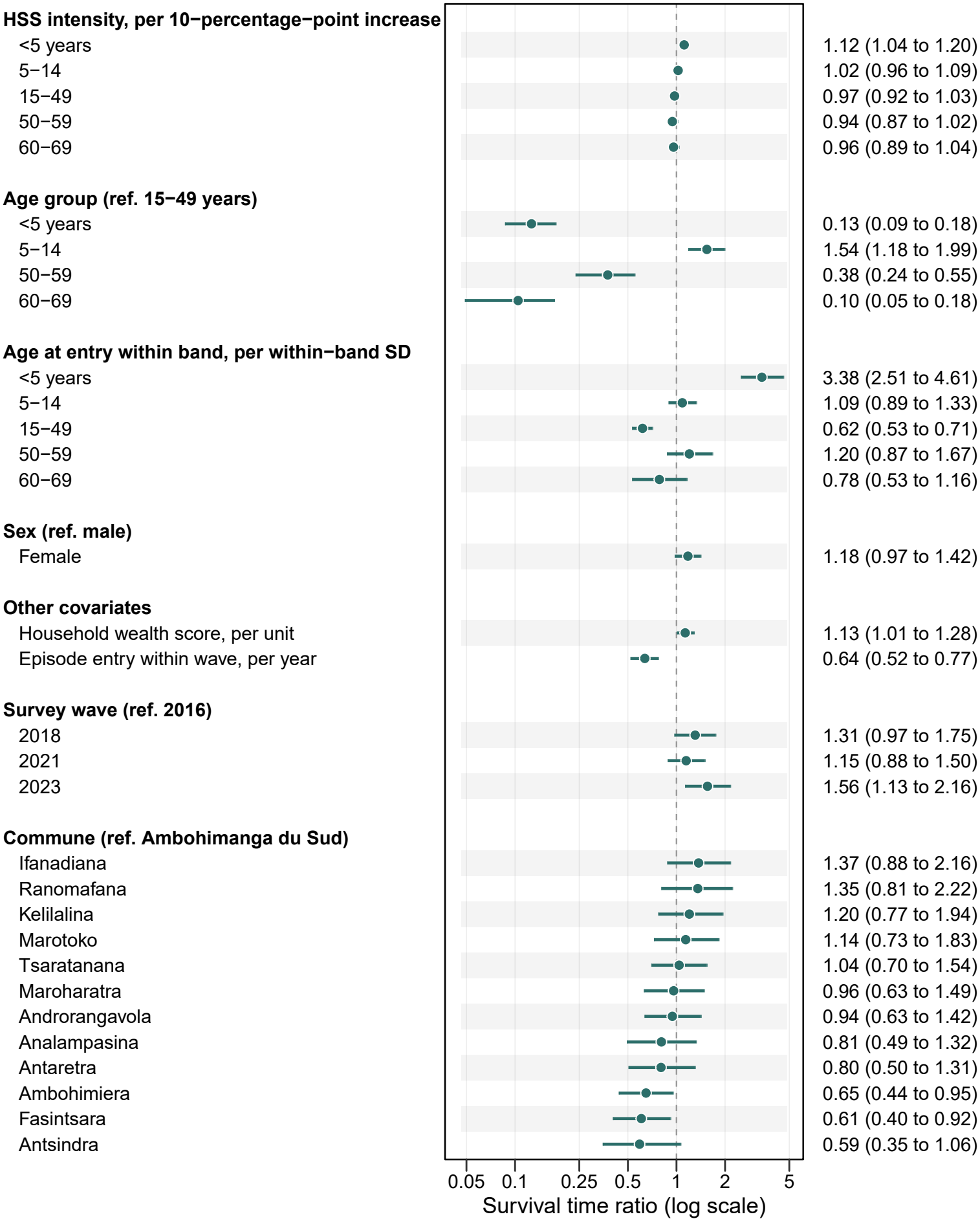
Coefficients of the fully adjusted model. Survival time ratios with 95% credible intervals, on the log scale. A ratio above 1 indicates longer survival and therefore lower mortality. The “age group” coefficients are reported differently from the other blocks: because the Weibull shape varies by age band, we combined the regression coefficient and the shape parameter, and report the ratio of the times at which each band reaches a cumulative mortality threshold. We chose 2%, the highest threshold reached within the observed follow-up in every band. The coefficients for “age at entry within band” are standardised within each band. One standard deviation (SD) is 1·7 years for children under 5, 3·2 for ages 5–14, 9·7 for 15–49, 2·9 for 50–59 and 2·7 for 60–69, so those five coefficients are not directly comparable with one another. This variable was included to adjust for the mortality gradient within each band. The intercept, the shape sub-model and the random-effect standard deviations are not shown.

**Fig. S4.**
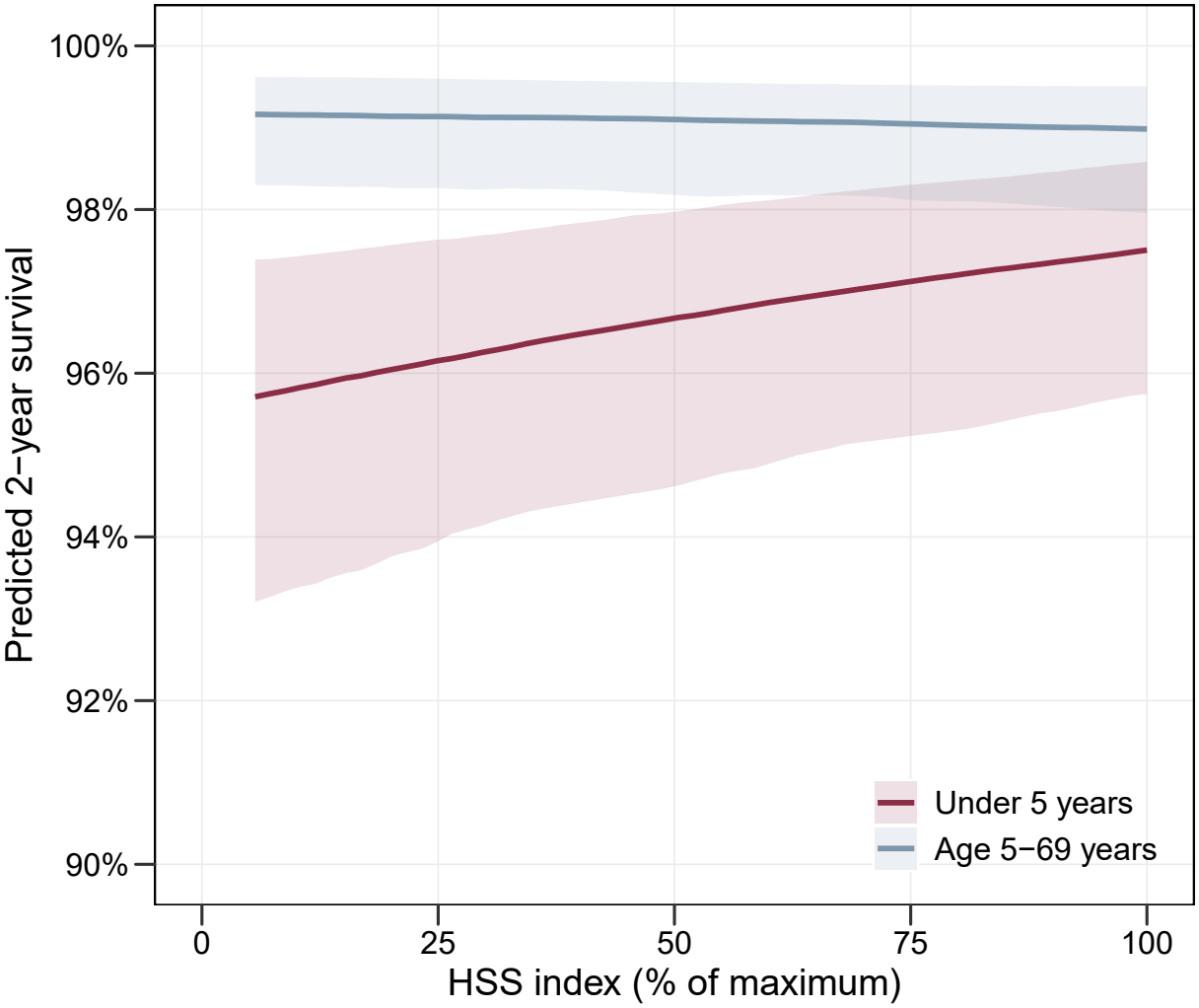
Modelled two-year survival against HSS intensity. Posterior median with 95% credible interval, for children under 5 and for everyone aged 5–69. The 5–69 curve aggregates the four older bands by weighting each band’s expected deaths by its person-years. A two-year horizon is used because 62·8% of episodes are still open at two years against 0·4% at five. The axis begins at zero, but the curves begin at 5·6, the lowest observed index value.

### S11 Posterior predictive checks and sensitivity to prior choice

#### Posterior predictive checks

We assessed calibration by simulating a survival time for every episode from the posterior predictive distribution and comparing the implied mortality rate with the rate observed to assess whether predictions were close to the true observed values for three key variables: age group, HSS index quintile and survey wave (table S6). The observed rate fell inside the 95% credible interval in all 14 strata of those variables. Observed values slightly exceeded predicted values in 12 of the 14 strata, indicating mild systematic under-prediction. The largest single discrepancy was at ages 60–69, where the observed rate of 30·4 deaths per 1000 person-years exceeded the predicted 26·2 (observed/predicted 1·16) while remaining well inside a credible interval of 16·7 to 38·5. These results demonstrate that the model 95% posterior intervals contain the observed value across all strata of the key variables and, in most cases, are close to the true value.

#### Sensitivity to the choice of priors

We assessed the sensitivity of our estimate to the choice of priors. For all coefficients, priors are centred on zero, which pulls our estimates towards the null. We fitted our main model with different priors on the five age-specific HSS intensity coefficients, leaving all other priors unchanged: we compared a narrow prior (Normal(0, 0*·*0025)), the intermediate prior used in our main analysis (Normal(0, 0*·*005)), a wide prior (Normal(0, 0*·*01)), and a model in which those five coefficients carry no prior at all (improper flat prior), so that the estimate is purely empirical. The results in figure S5 provide strong evidence that the direction of the effect does not depend on the prior: the credible interval excluded the null under every prior, from the narrowest (1·05 [95% CrI 1·00 to 1·09]) to the improper flat prior (1·24 [1·10 to 1·41]).

**Table S6.** Posterior predictive validation: predicted and observed mortality rates by age group, HSS index quintile, and survey wave. This comparison is done by simulating survival times for every episode from the fitted model and comparing those with observed survival time. Predicted and observed rates are both weighted by the household survey weight. The credible interval is the 95% posterior predictive interval. The Observed / predicted ratio and the observed – predicted difference are shown. CrI = credible interval. HSS = health system strengthening.

| **Characteristic** | **Predicted mortality rate per 1000 person-years (95% CrI)** | **Observed mortality rate per 1000 person-years** | **Difference (observed − predicted)** | **Observed / predicted** | **Observed rate falls within 95% CrI** |
|---|---|---|---|---|---|
| **By age group** |  |  |  |  |  |
| <5 | 27·4 (23·1 to 31·8) | 27·7 | +0·3 | 1·01 | Yes |
| 5-14 | 3·3 (2·4 to 4·2) | 3·4 | 0·0 | 1·01 | Yes |
| 15-49 | 5·1 (4·1 to 6·2) | 5·2 | +0·1 | 1·01 | Yes |
| 50-59 | 11·3 (6·9 to 16·3) | 12·0 | +0·7 | 1·06 | Yes |
| 60-69 | 26·2 (16·7 to 38·5) | 30·4 | +4·1 | 1·16 | Yes |
| **By HSS index quintile** |  |  |  |  |  |
| 1 (bottom), mean 7 | 11·3 (9·2 to 13·7) | 12·0 | +0·6 | 1·06 | Yes |
| 2, mean 17 | 10·5 (8·7 to 12·4) | 11·3 | +0·8 | 1·08 | Yes |
| 3, mean 34 | 7·9 (6·1 to 9·6) | 7·0 | -0·9 | 0·89 | Yes |
| 4, mean 56 | 6·4 (5·1 to 8·2) | 6·8 | +0·3 | 1·05 | Yes |
| 5 (top), mean 91 | 5·2 (4·0 to 6·7) | 5·2 | 0·0 | 0·99 | Yes |
| **By wave** |  |  |  |  |  |
| 2016 | 11·5 (9·3 to 13·9) | 11·9 | +0·4 | 1·03 | Yes |
| 2018 | 8·8 (6·7 to 11·0) | 8·9 | +0·1 | 1·01 | Yes |
| 2021 | 7·7 (6·4 to 9·4) | 8·0 | +0·2 | 1·03 | Yes |
| 2023 | 5·8 (4·4 to 7·3) | 5·9 | +0·2 | 1·03 | Yes |

The choice of prior does affect the magnitude, but our prior choice yields conservative effect estimates that, if anything, understate the intervention effect. Under a flat prior (the least informative prior possible), we obtained a survival time ratio of 1·24 per 10-percentage-point increase, against 1·12 (95% CrI 1·04 to 1·20) in the main model with the (Normal(0, 0*·*005)) prior; on the coefficient scale, the prior of the main model halved our estimate compared to the data-only estimate. A prior that halves a coefficient is sceptical rather than weak, and we refer to it as such. Given our existing evidence of a positive impact on under-5 mortality in this setting, ^4^ a prior centred on no effect, and strong enough to remove half of the signal in the data, is thus a highly conservative choice.

**Fig. S5.**
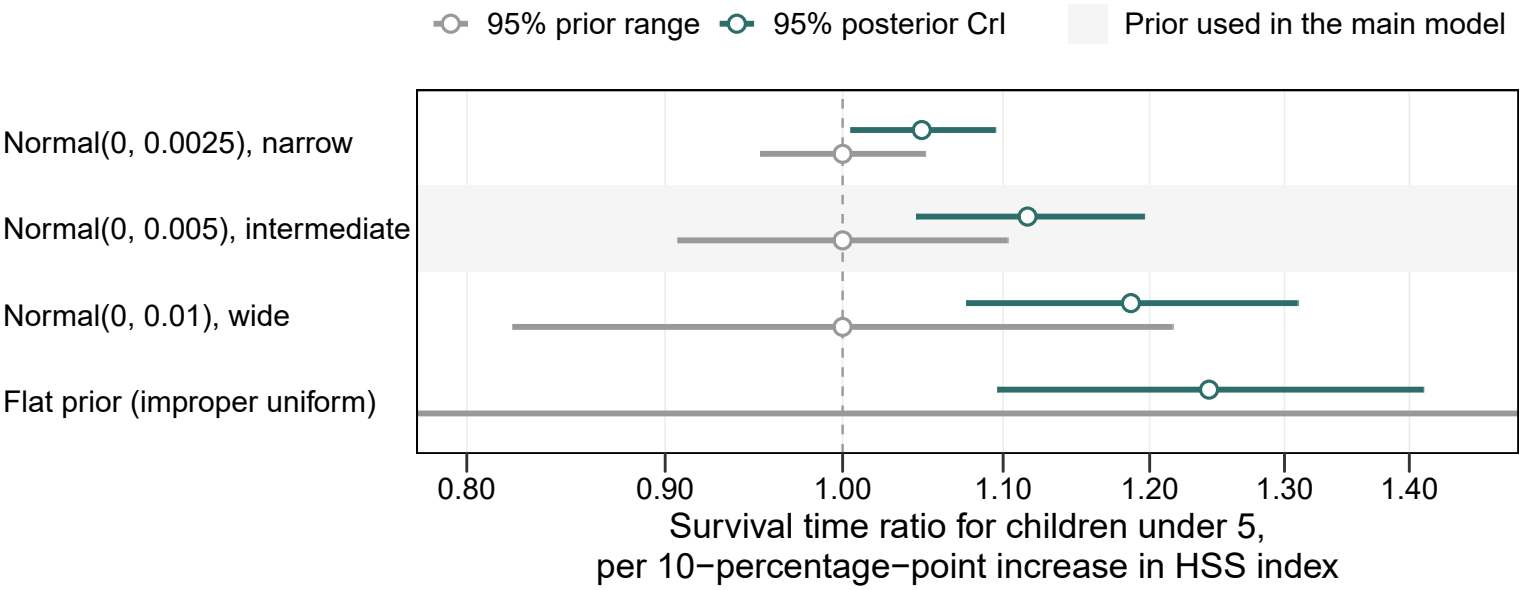
Sensitivity analysis to the choice of prior. This figure shows the influence on our results of changing the prior on the under-5 HSS intensity coefficient. Grey intervals show the 95% range each prior places on the under-5 survival time ratio before any data are seen; teal intervals show the 95% credible interval of the posterior under that prior. Priors are ordered from narrowest to widest, and the shaded row marks the prior used in our main model. All priors are centred on no effect, which is why the grey intervals are symmetric around 1. The bottom row removes the prior entirely, giving a purely empirical estimate. That prior is the improper flat prior *p*(*β*) ∝ 1, which provides results that are equivalent to using traditional, non-Bayesian methods.

### S12 Oaxaca–Blinder decomposition

We aimed to assess the role of HSS in explaining mortality differences between the initial intervention and the expansion area. The observed crude mortality difference between the initial intervention area and the expansion area reflects differences in measured HSS intensity as well as other factors, such as population composition, socioeconomic status, and different commune-level mortality trends. Therefore, we used an Oaxaca–Blinder decomposition ^26,27^ to isolate the effect of HSS intensity from commune differences across other variables, following the logic described in eq. (5). Importantly, Oaxaca–Blinder decomposition provides a different way for ascertaining the HSS effect on mortality, without the need of the counterfactual HSS intensity index without NGO support, and provides a way to triangulate the result of our counterfactual analysis.

In Oaxaca–Blinder decomposition, the total mortality gap between the initial intervention and the expansion area is the difference between the two areas at their observed HSS intensity. The residual gap is the mortality difference that remains when both areas are set to a single common HSS intensity. The explained component is the total gap minus the residual gap, and represents the part of the observed difference attributable to measured HSS intensity.

The decomposition requires choosing a common reference HSS intensity value for both areas. In practice, the decomposition analysis results often remain similar when reasonable reference values are chosen. We report results with three different reference values, which are (1) the observed mean intensity in the expansion area, (2) the mean in the initial intervention area, and (3) zero. The first falls within the observed data range and carries the most direct interpretation, answering what mortality in the initial intervention area would have been at the HSS intensity of the expansion area. Zero lies below the observed minimum of 5·6 and therefore extrapolates beyond the data. On the ratio scale, the three reference values should give almost identical results, because both areas share the exposure coefficient and it largely cancels at a common intensity; on the absolute scale they will not necessarily be in perfect agreement, because the rate transform is non-linear and the two areas sit on different baselines. The spread across references serves as a sensitivity analysis for our main, counterfactual, analysis.

Among children under 5, modelled mortality was 37·9% (95% CrI 28·3 to 46·8) lower in the initial intervention area than in the expansion area, a difference of 12·1 (7·5 to 17·9) deaths per 1000 person-years, at observed mean HSS intensities of 61·9 and 18·6 respectively. Setting both areas to the expansion area’s observed intensity left a residual gap of 22·4% (11·9 to 32·0), so measured HSS intensity accounted for 40·0% (18·2 to 65·9) of the total gap, equivalent to a 15·3% (6·1 to 24·5) reduction in under-5 mortality.

Regardless of the choice of reference intensity, results were almost identical: the explained share of HSS intensity was 40·0% at the intensity level of the expansion area (reference value (1)), 39·6% at the intensity level of the initial intervention area (2) and 40·3% at zero (3), and the corresponding mortality reductions were 15·3%, 15·2% and 15·4%. On the absolute scale, the same three references gave 4·8, 6·3 and 4·1 deaths averted per 1000 person-years. The figures in the preceding paragraph use the expansion area’s observed intensity, the only reference value falling inside the observed data range.

The Oaxaca–Blinder decomposition and the counterfactual prediction recovered an almost identical absolute reduction: 4·8 (95% CrI 1·9 to 8·7) deaths per 1000 person-years attributable to measured HSS intensity under the decomposition, against 5·1 (2·0 to 9·3) averted when HSS intensity in the initial intervention area is returned from 61·9 to its value without NGO support of 15·5. On the percentage scale the two estimates diverged, 15·3% against 21·0%, but this reflects two different denominators rather than a substantive difference in the estimated effect. The decomposition measures the reduction against the expansion area, which is its reference category, whereas the counterfactual measures it against the initial intervention area’s own mortality at the counterfactual intensity. The 15% and 21% reductions therefore represent different quantities: 15% of the between-area gap measured against the expansion area, and 21% of the initial intervention area’s own counterfactual mortality.

### S13 Sensitivity analyses

We conducted a range of sensitivity analyses to investigate whether our results were robust to non-random allocation of the HSS intervention, to different ways of constructing the HSS index, to the inclusion of additional model parameters such as cluster random effects, and covariate adjustments. Figure S6 shows the under-5 exposure effect under every specification described below.

**Fig. S6.**
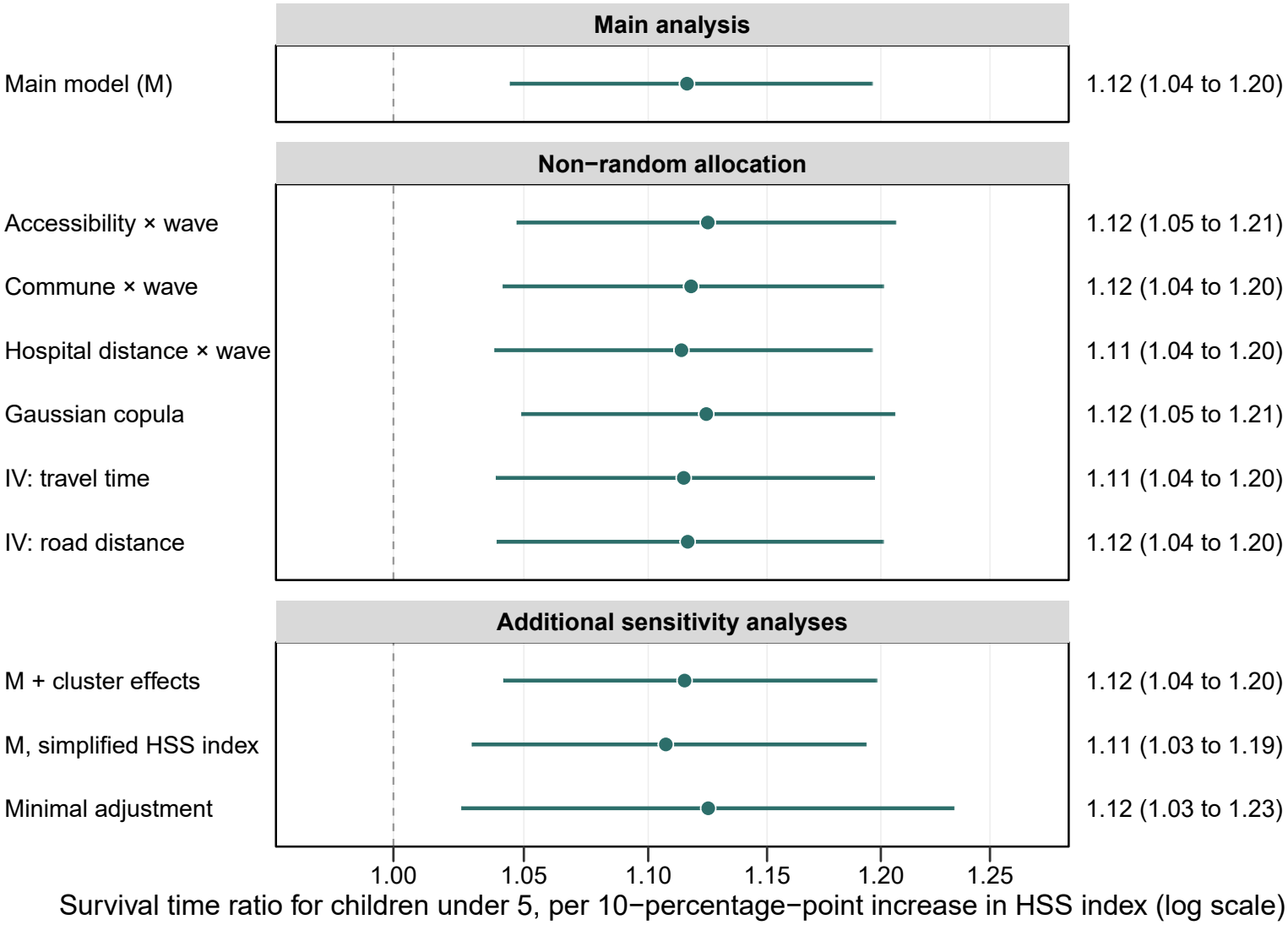
Robustness of the under-5 health system strengthening benefit across model specifications. Survival time ratios for children under 5 per 10-percentage-point increase in the HSS index, with 95% credible intervals, on a logarithmic scale. The main model (M) is shown first. Specifications addressing non-random allocation are the accessibility *×* wave model, the commune *×* wave model, the hospital distance *×* wave model, the Gaussian copula correction, and the two instrumental variable (IV) control functions, which differ only in the accessibility measure used to build the instrument. Additional sensitivity analyses add cluster random intercepts to the household random intercept of the main model, substitute the simplified HSS index, and drop the covariate adjustment to a minimal set. Sensitivity to the choice of prior is shown separately in figure S5. A ratio above 1 indicates longer survival, that is, lower mortality; the dashed line marks no effect. All specifications are fitted to the same dataset (n = 14 044 individuals).

#### Analyses addressing non-random allocation of the intervention

Rollout order and HSS intensity were determined in part by road access and proximity to the district capital and Pivot headquarters (see S1). Commune fixed effects absorb time-invariant differences in mortality between communes arising from that selection, but they cannot absorb differential (secular) mortality trends across communes: if more accessible communes were improving faster for reasons unrelated to health system strengthening, the exposure coefficient would absorb this improvement and incorrectly attribute it to HSS intensity. We therefore estimated five further specifications, presented below broadly in order of how much they assume, from fewest assumptions to most. The first three add parameters to the survival model directly, two as measured interactions and one as a random effect; the fourth and fifth are survival models using control functions, that is, the main model with a single additional regressor obtained from a first-stage regression of the exposure on exogenous covariates:

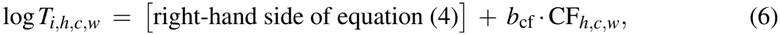

where CF*_h,c,w_* is the correction term. All other covariates, the random effects, the survey weighting and the Weibull specification remain unchanged.

#### Differential trends by accessibility

The first specification allows communes at different accessibility levels to follow different mortality trajectories, by interacting commune-level travel time with wave. For each commune, accessibility was measured as the travel time from its primary health centre to the Pivot headquarters in Ranomafana, computed on the OpenStreetMap (OSM) road and footpath network for Ifanadiana District, in which every path, residential area and building had previously been mapped through a participatory exercise and contributed to OSM. ^28,29^ Routing used the r5r package (version 2.3.0), an R interface to the Conveyal R5 engine (version 7.4.0). ^30,31^ Driving and walking times were computed separately for every health centre: driving time was used wherever a car-accessible route existed, and walking time otherwise. Driving speeds were those implied by the OSM road class speed tags rather than a fixed value; walking was set at 3·6 km/h, validated in situ in Ifanadiana in prior research, ^28^ and adjusted for terrain by Tobler’s hiking function applied to an elevation model of the district. The measure takes one value per commune and is therefore collinear with the commune fixed effects, so only its interaction with survey wave is identified.

The accessibility *×* wave interaction allows mortality trends to differ along the accessibility gradient. Its coefficients are interpreted as the difference in log survival time per standard deviation of travel time, relative to the 2016 wave. This specification is the most parsimonious of the three in its assumptions, as it requires no instrument and no exclusion restriction, and directly addresses the selection concern.

The results show that when the accessibility *×* wave interaction was added, the under-5 exposure effect remained practically unchanged. The survival time ratio was 1·12 (95% CrI 1·05 to 1·21) per 10-percentage-point increase in the HSS index, versus 1·12 (1·04 to 1·20) in the main model, with the credible interval being 5% wider. Accessibility trends ran counter to the direction of the concern. Coefficients were 0·16 (*−*0·08 to 0·41) in 2018, 0·20 (*−*0·00 to 0·41) in 2021 and 0·31 (0·07 to 0·54) in 2023, indicating that more remote communes were on *improving* trajectories relative to more accessible ones, by an increasing margin and conditional on measured exposure. The trend provides evidence against selection bias in the programme towards communes with more favourable mortality trends.

#### Commune-specific trends

While the previous accessibility *×* wave specification introduces a common mortality trend based on commune-level road access and time, the commune-specific trends specification is somewhat more flexible as it allows each commune to follow a different mortality trajectory across time, independently of accessibility. To achieve this, we created a commune *×* wave variable that was added as a random effect to the main model. This allows every commune to depart from the district-wide trend in each wave by its own amount, estimated from the data rather than tied to a measured covariate. The commune fixed effects are retained, so the random term absorbs only the deviation of a commune in a given wave from the average of that commune, which is precisely the differential trend the fixed effects cannot absorb. The term is estimated across all 52 different commune–wave levels observed in the data.

As shown in figure S6, the under-5 survival effect remained robust to the use of commune-specific survival trend. The survival time ratio was 1·12 (1·04 to 1·20) per 10-percentage-point increase in the HSS index, against 1·12 (1·04 to 1·20) in the main model, with the credible interval becoming 5% wider. While this result provides evidence of commune-by-wave heterogeneity—the commune *×* wave standard deviation was 0·27 (95% CrI 0·06 to 0·47) on the log survival time scale, against 0·89 (0·72 to 1·06) for the household random intercept—it shows that the result was not driven by differential mortality trajectories; we would have seen an attenuation of our effect if that were the case.

#### Differential trends by distance to the district hospital

The third specification assesses whether the inclusion of a hospital variable changes the association between HSS and under-5 survival. We ran this robustness analysis because interventions at the district hospital did not vary between communes and were therefore not included in the HSS index. As HSS intensity was the highest in the initial intervention area where the hospital was located, our result could be confounded by proximity to the district hospital and the exposure coefficient would absorb part of the hospital effect, potentially overstating the influence of commune-level HSS. We therefore interacted wave with the walking distance from each of the 80 survey clusters to the district hospital, routed on the same OSM transport network, described above.

The inclusion of the hospital distance *×* survey wave interaction barely changed the under-5 survival time ratio: 1·11 (95% CrI 1·04 to 1·20) per 10-percentage-point increase in the HSS index, versus 1·12 (1·04 to 1·20) in the main model. The hospital effect varied over time. In the 2016 wave, individuals living further from the hospital had a shorter survival time, with a survival time ratio of 0·70 (95% CrI 0·55 to 0·90) per standard deviation of distance (25·4 km). This gap narrowed in later waves, to 0·87 in 2018 and 2021 and 0·92 (0·70 to 1·20) in 2023. This trend suggests that over time, the survival gap between individuals closer and further away from the hospital narrowed, the opposite of the pattern that confounding by hospital interventions would produce.

#### Gaussian copula correction

The fourth specification uses a Gaussian copula correction, ^32,33^ which identifies endogeneity (i.e., the exposure being associated with other causes of mortality that the model does not fully account for) from the joint distribution of the exposure and the error term rather than from an external instrument, and is implemented as a control function. Identification rests here on the endogenous regressor being non-normally distributed, which holds, as the HSS index is bounded and right-skewed. The copula method assumes a Gaussian dependence structure between exposure and error, which cannot be verified with the data.

The HSS index was regressed on all exogenous covariates, including commune and wave fixed effects, and the residual *r_h,c,w_* was transformed to a normal score by its rank:

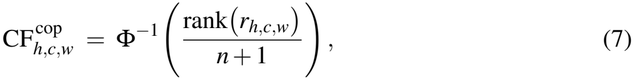

where Φ*^−^*^1^ is the standard normal quantile function and *n* the number of episodes. The under-5 effect was 1·12 (1·05 to 1·21), and the correction term was *−*0*·*06 (*−*0*·*16 to 0·04). That term was estimated with reasonable precision and was close to zero, which provides evidence against endogeneity and therefore removes one of the obstacles to reading the estimate causally.

#### Instrumental variable approach

The fifth specification uses an instrumental variable approach ^34,35^ in control-function form, with the instrument constructed as the interaction between annual Pivot expenditure, which varies over time at district level, and accessibility, which varies across communes but not over time. The first stage is given by the following equation, with the first-stage residual subsequently entering the outcome model as the correction term in equation (6):

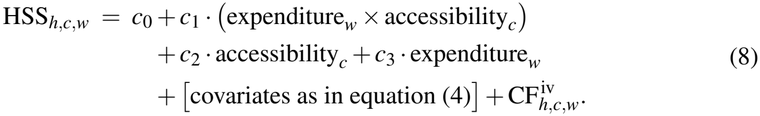

We used two different accessibility measures, both defined at commune level and both anchored on the commune’s primary health centre: the travel time from that health centre to Pivot headquarters, and the straight-line distance from that health centre to the nearest road. Each was entered as 1*/*(1 + *x*). The two correlate closely across the 13 communes (Spearman 0·96) and provide alternative measurements of remoteness. The first stage was strong by conventional criteria, with F statistics on the excluded instrument of 27 and 17, clustered at commune-wave, which is the level at which the instrument varies. The first-stage regressions were unweighted, whereas the outcome models carried the survey weights. The under-5 effect was 1·11 (1·04 to 1·20) and 1·12 (1·04 to 1·20), and the control-function terms were 0·13 (*−*0*·*69 to 0·92) and *−*0*·*07 (*−*0*·*84 to 0·70).

We report the instrumental variable estimates mainly for completeness and note that their ability to estimate the “true programme effect” in the presence of non-random allocation is limited here for two reasons. First, the HSS index is almost entirely a commune-by-wave quantity—99·9% of its variance lies between commune-wave cells—so the instrument, itself an accessibility-by-time interaction, is identified from 52 cells, of which the commune and wave fixed effects absorb 16. The first stage is strong on the variation that remains, explaining 28% and 19% of the residual variance in the index after the fixed effects and covariates, but it rests on few effective observations, and the control function it produces is a generated regressor whose first-stage uncertainty the outcome model does not propagate. The control-function terms show the consequence: at 0·13 (*−*0*·*69 to 0·92) and *−*0*·*07 (*−*0*·*84 to 0·70), each interval spans roughly eight times the width of the Gaussian copula correction term above, wide enough to accommodate substantial endogeneity in either direction. The specification therefore has little power to detect confounding, and its agreement with the main model is correspondingly uninformative. Second, instrumental variables require the exclusion restriction to hold, that is, the instrument must affect the outcome only through the exposure. The accessibility-trend specification above provides direct evidence against that restriction, as accessibility interacted with time on survival, conditional on exposure, with a non-zero coefficient by 2023 (0·31, 0·07 to 0·54), albeit in a direction that provides evidence against selection effects. The hospital distance *×* wave specification provides a similar result. Because the instrument is itself an accessibility-by-time interaction, this is precisely the pathway the exclusion restriction requires to be absent.

#### Additional sensitivity analyses

Beyond the specifications addressing non-random programme allocation, we conducted three further sensitivity analyses. Estimates were practically unchanged when cluster random intercepts were added to the household random intercepts of the main model, and credible intervals were marginally wider—by about 1% for the under-5 exposure coefficient and 4–6% for the commune, wealth and timing terms. The household standard deviation was 0·88 (0·72 to 1·06) against 0·17 (0·01 to 0·38) for clusters, indicating that shared mortality risk in this population sits predominantly at the household rather than the village level.

We also refitted the main model with the simplified HSS index, in which all interventions are summed irrespective of building block and min–max scaled to 0–100. The simplified and the main index were strongly correlated (Pearson’s *ρ* = 0*·*99), and the under-5 survival time ratio under the simplified index was 1·11 (1·03 to 1·19), against 1·12 (1·04 to 1·20) in the main model. How the index is weighted across building blocks therefore makes little difference to the estimate, which reflects the largely simultaneous rollout of interventions across communes described in S6.

Finally, we refitted the model with a minimal covariate set, retaining only the age group *×* HSS index interaction, the wave and commune fixed effects, the age-specific Weibull shape and the household random intercept, and dropping sex, wealth, age at entry within band and the within-wave timing term. The under-5 survival time ratio was 1·12 (1·03 to 1·23), against 1·12 (1·04 to 1·20) in the main model. Removing the covariate adjustment therefore left the point estimate unchanged and widened the credible interval by about a third, which is what would be expected if these covariates are largely orthogonal to HSS intensity and act mainly by reducing residual variance rather than by removing confounding.

### S14 District population size and composition

For estimates of the number of deaths averted and for the cost-effectiveness analyses (see below), we required the Ifanadiana district population size. We estimated this number using a 2021 door-to-door census covering 80 of the district’s 195 fokontany,^36^ validated against residential building density. The door-to-door census counted 1·39 times as many people as a previous official census (INSTAT, 2018, projected to 2021) where both exist, a discrepancy that holds against a 2·8% growth assumption, based on national statistics, ^37^ as well as a 2% one, based on district-level data, ^36^ and therefore reflects a difference between censuses rather than the growth rate assumptions. We calculated the adjustment factor as the population-weighted ratio of census to official counts (sum of census divided by sum of official). This adjustment is the conservative end of the plausible range: 75% of the fokontany in the census are in the initial intervention area and had lower discrepancies (ratio: 1·28) than the expansion area fokontany (ratio: 1·49). Therefore, our adjustment factor of 1·39 is lower than adjusting for the area-weighted composition, which would give 1·47. We assumed the under-5s to represent 18% of the total population. This value was applied uniformly across communes and years; it is supported by Pivot’s 2021 census, which measured 17·9%, and by the IHOPE 2014 recruitment cross-section, in which under-5s were 17·1% of the roster.

### S15 Cost-effectiveness analysis

To estimate the cost-effectiveness of the HSS intervention delivered by the MoPH—NGO partnership, we calculated the comprehensive incremental cost per under-5 year of life lost (YLL) averted and per disability-adjusted life-year (DALY) averted, based on Pivot’s audited expenses for HSS delivery across community, primary health centre and district hospital levels. The YLL averted are the incremental health benefit of the intervention, which we estimated, as described above, by comparing mortality under the observed HSS intensity with mortality under a counterfactual in which only interventions implemented in the absence of the MoPH—NGO partnership had taken place. DALYs were obtained from YLLs using a conversion procedure described below.

In this cost-effectiveness analysis, we aimed to include all costs that were incurred to produce the HSS interventions captured in the HSS index over the nine years of follow-up. These costs comprise the resources used for rollout, service delivery, management, and routine monitoring and evaluation, all staff time relevant to HSS, together with the overhead expenses that supported these activities. Expenses that did not serve the delivery of HSS were excluded in principle: fundraising, scientific research to produce general knowledge (other than routine monitoring and evaluation), design and planning for expansion beyond the intervention area, and organisational development, advocacy and partnership development for purposes beyond HSS. In practice, Pivot’s accounts do not fully separate these activities, so our costs are likely over-inclusive, especially in the audit statements, which contain broad, aggregated cost categories. The numbers presented here should be interpreted as the *empirical, historical cost of the HSS intervention as implemented*, rather than the replication cost, as possible inefficiencies, the trial and error of implementation, and some expenses for activities beyond HSS were included. Our approach to HSS delivery costing was consistent with the WHO-CHOICE (Choosing Interventions that are Cost-Effective) guideline definitions, which include programme costs as well as point-of-delivery costs: “[p]rogramme costs include costs incurred at the administrative levels of the district, provincial or central-levels, i.e. the costs incurred at a level other than the delivery point of an intervention to beneficiaries. The components include such items as administration, training or media campaigns. […] This requires identifying all resources involved to establish and run each intervention, including the necessary overheads” ^38^ (pp. 2–3).

We estimated HSS delivery costs from the same underlying data, the financial accounts of Pivot, at two levels of aggregation: i) the statement of functional expenses in the audited financial statements, and ii) the more granular account and class codes of the general ledger.

#### Primary approach: statement of functional expenses

As a tax-exempt 501(c)(3) nonprofit, Pivot, officially registered as Pivot Works, Inc, in Massachusetts, files annual reports in the form of US Internal Revenue Service (IRS) Form 990 (F990). Pivot also publishes annual financial statements, which are prepared from the same records as the F990 and audited by an independent accounting firm. The F990s are publicly available for 2014–2023, ^39^ and the audit reports for 2017–2023; ^40^ Pivot provided access to the 2014–2016 audit reports. We used the audit reports, which contain a statement of functional expenses (in the same categories as in Part IX of F990). The statement of functional expenses allocates every expense to programme services, management and general, or fundraising. According to the audit reports, expenses related directly to a programme or supporting activity are charged directly to that programme or activity, whereas expenses common to several functions are allocated by estimates of the management team. From fiscal year 2018 onwards, the audit reports specify the method: time- and effort-based allocation for salaries, related benefits and payroll taxes, and headcount-based allocation for occupancy. The audited statements and Part III of the F990 also separate programme services into Madagascar Healthcare Services and scientific research. We used the allocation in the statement of functional expenses for our main estimate because Pivot made the allocation for financial reporting purposes, before and independently of this study; the allocation (including the allocation rule) is publicly available and was audited as part of the financial statements in every year.

For our main estimate, HSS delivery costs are defined as the expenses of Madagascar Healthcare Services, which accounted for 79·9% of Pivot’s total expenses over fiscal years 2014–2023 (table S7). These expenses include the share of the salaries of key officers and employees that Pivot allocates to programme services; the salaries, wages, benefits and payroll taxes of most local and international staff; travel; programme operations; and professional fees, office expenses, occupancy and depreciation. The main estimate therefore includes overheads, as WHO-CHOICE requires, to the extent that Pivot charges or allocates overheads to the programme. We excluded expenses for scientific research, including the IHOPE study, and for fundraising, as neither is a cost of delivering the intervention. We also excluded management and general expenses, such as accounting, audit and legal fees, US office expenses and the share of staff salaries that Pivot allocates to general administration, as these organisation-wide expenses are not directly related to delivery. We converted fiscal-year expenses (table S7) to calendar years, the time unit of follow-up: calendar year 2020 adds a quarter of fiscal year 2021 to fiscal year 2020 (January to September 2020), and each later calendar year combines three quarters of one fiscal year with a quarter of the next. For the last quarter of 2023, we used the programme service expenses in the fiscal year 2024 audit report net of the research expenses in Pivot’s annual impact report for that year.

We also report a costing scenario that restricts costs to commune-level HSS delivery, to match costs to the effect our model identifies. Hospital and other district-level interventions did not vary between communes, so they did not enter the HSS index, and their effects were absorbed by the wave and commune fixed effects rather than by the estimated HSS survival benefit. To exclude their costs, we used Pivot’s transaction-level data for 2017–2023, in which each transaction was assigned by category to commune-level delivery or to the district hospital. Hospital-level costs accounted for 41% of classified HSS delivery costs over this period. Pivot staff indicated that the hospital share was higher before 2017, and a separate, internal costing exercise by Pivot put the referral hospital at 49% of per-person costs. Applying the 2017–2023 share to all years therefore likely overstates commune-level costs. We removed this share from the HSS delivery costs of the main estimate to obtain the commune-level HSS delivery costs. Per capita, commune-level HSS delivery costs were US$4 (nominal) in 2014 and US$13 in 2023, compared with US$6 and US$22 in the main estimate.

**Table S7.** Pivot’s expenses by function and fiscal year, 2014–2023 (US$) Expenses as reported in Pivot’s audited statements of functional expenses, in nominal US dollars. HSS delivery expenses correspond to the Madagascar Healthcare Services column, which excludes research; the audits’ Total Program Services, like column (B) of Part IX of the Form 990, also includes research. The total sums FY2014 to FY2023, that is January 2014 to September 2023. Pivot’s fiscal year ran from January to December until 2019; fiscal year 2020 covered the nine months to 30 September 2020, and later fiscal years ran from October to September. FY2015 is shown as restated in the FY2016 audit report. FY2021 is shown as restated in the FY2022 audit report, which moved expenses between functions without changing the total. FY = fiscal year. US$ = United States dollars.

| **Fiscal year** | **Period covered** | **HSS delivery expenses** | **Other functions** |  |  | **Total expenses** | **Source** |
|  |  |  | **Scientific research** | **General and Administrative** | **Fundraising** |  |  |
|---|---|---|---|---|---|---|---|
| FY2014 | Jan–Dec 2014 | 1 323 269 | 186 907 | 154 718 | 1380 | 1 666 274 | Audit report FY2014/15 |
| FY2015 | Jan–Dec 2015 | 2 120 509 | 36 984 | 165 472 | 0 | 2 322 965 | Audit report FY2016 (restated) |
| FY2016 | Jan–Dec 2016 | 2 861 770 | 267 347 | 281 024 | 357 601 | 3 767 742 | Audit report FY2016 |
| FY2017 | Jan–Dec 2017 | 2 850 795 | 89 956 | 334 012 | 389 905 | 3 664 668 | Audit report FY2017 |
| FY2018 | Jan–Dec 2018 | 3 084 592 | 383 998 | 345 450 | 314 120 | 4 128 160 | Audit report FY2018 |
| FY2019 | Jan–Dec 2019 | 4 885 249 | 426 418 | 371 478 | 306 042 | 5 989 187 | Audit report FY2019 |
| FY2020 | Jan–Sep 2020 | 2 686 617 | 323 473 | 307 180 | 173 312 | 3 490 582 | Audit report FY2020 |
| FY2021 | Oct 2020–Sep 2021 | 5 142 530 | 546 983 | 266 692 | 212 398 | 6 168 603 | Audit report FY2022 (restated) |
| FY2022 | Oct 2021–Sep 2022 | 4 922 070 | 501 350 | 494 701 | 264 442 | 6 182 563 | Audit report FY2022 |
| FY2023 | Oct 2022–Sep 2023 | 6 102 487 | 593 285 | 796 375 | 175 174 | 7 667 321 | Audit report FY2023 |
| **Total** | **Jan 2014–Sep 2023** | **35 979 888** | **3 356 701** | **3 517 102** | **2 194 374** | **45 048 065** |  |

#### Secondary approach: general ledger

Our second approach uses Pivot’s general ledger, which records each transaction with the account and class codes assigned when the transaction was booked. Because these codes were created for Pivot’s operations, rather than following the broad categories of the statement of functional expenses, the general ledger allows a finer classification of expenses, so that further expenses unrelated to HSS delivery can be removed. Pivot locks the books for each fiscal year once the audit starts, which prevents any post-hoc reclassification of entries.

To implement the ledger-based costing, the Pivot chief financial officer (CLZF) extracted all expenses recorded in 2014–2023, kept the original account and class codes, and grouped the expenses into cost categories. Annual ledger totals were within 3% of the functional-expense totals in each year from 2016 to 2023; in 2014–2015, before the current account and class codes were fully available, the difference was 8% (tables S7 and S8). CLZF and MHB then agreed on the classification of every cost category according to whether its expenses served the delivery of HSS in Ifanadiana District. Table S8 summarises the expenses and their classification by broad category, combining the categories excluded from HSS delivery in one row. As both our primary and secondary estimates draw on the same underlying accounts, comparing the two approaches assesses whether the cost estimate is robust to the choice of cost breakdown, i.e., routine functional cost allocation for audit purposes or a study-specific, line-item classification.

For the ledger estimate of HSS delivery costs, we followed the classification shown in table S8. Categories directly related to HSS delivery were included in full: direct programme costs, programme operations, monitoring and evaluation and information systems, and the leadership and management of the Madagascar programme, including expatriate staff whose roles supported delivery. Finance, human resources, information technology and general services support all of Pivot’s functions, and the general ledger, unlike the statement of functional expenses, does not divide their costs between functions or locations; we assumed that half of these costs served HSS delivery. All other categories were excluded in full: scientific research, fundraising, US board and governance expenses, the write-off of a grant receivable, which is an accounting adjustment rather than the use of a resource, expenses outside the Ifanadiana intervention (eg, a national oxygen therapy project in 2023), the administration of the US office, the management part of the Brigham and Women’s Hospital contract, and benefits, such as housing and home-leave travel of expatriate and international staff.

#### Analysis inputs and method

The cost-effectiveness analysis valued only mortality and morbidity benefits. We did not incorporate benefits from reduced health-care costs, reduced travel time, lower out-of-pocket and catastrophic expenditure, or indirect economic benefits such as increased productivity. The analysis therefore understates the total benefits accruing from the intervention.

Deaths averted were computed from the posterior draws of the survival model as the difference between mortality under the counterfactual index and under the observed index, applied to the total population at risk to obtain the total YLLs and DALYs averted. More formally, the incremental cost-effectiveness ratios (ICERs) were calculated as follows:

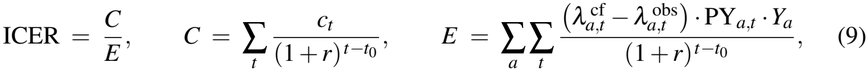

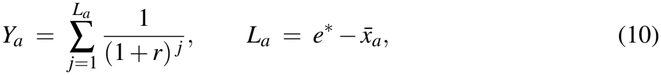

where *C* is the discounted cost, *E* the health effect in discounted YLL averted, *t* the calendar year, *t*_0_ the 2014 base year, *a* the age group and *r* the discount rate. The cost in year *t* is denoted by *c_t_* and is pro-rated to the share of the year covered by follow-up (May 2014 to June 2023), so that costs and deaths averted refer to the same period; *λ* ^obs^ and *λ* ^cf^ are the mortality rates under observed and counterfactual HSS intensity, PY*_a,t_* denotes person-years at risk in the district population in age group *a* in year *t*, *Y_a_* the discounted life-years gained per death averted, *e^∗^* the reference life expectancy at birth and *x̅_a_* the mean age at death observed in age group *a*. Because the counterfactual carries no Pivot costs, the incremental cost reduces to the total discounted cost, and the ratio is incremental despite its form. Government spending in the district, such as MoPH staff salaries, was not included, because district-level data on government spending are not available; we assumed this spending was the same with and without the partnership, so that it cancels out of the incremental cost. The ratios therefore measure the cost-effectiveness of NGO support added to a public health system that is present in both scenarios: government resources that the partnership drew into the district would raise the full cost, and government spending that the partnership displaced would lower the full cost.

Two discounts were applied, both at 3%, consistent with the WHO-CHOICE recommendation. ^41^ Equation (10) discounts over the life-years gained by each death averted, so that a year of life gained in late adulthood is worth less today than one gained in childhood. The denominators in equation (9) discount costs and health effects across calendar time to their present value in 2014. Discounting costs without also discounting life-years would overstate cost-effectiveness by roughly a factor of two. Costs are in nominal US dollars, as reported in Pivot’s accounts, and were not adjusted for inflation.

Life-years were valued against the Global Burden of Disease (GBD) 2019 reference life table, with life expectancy at birth of 88·9 years, ^42^ rather than against the life table for Madagascar. Applying this standard ensures comparability of our estimates with published cost-per-DALY figures. As the IHOPE study did not collect morbidity data, DALYs averted were obtained by scaling years of life lost by the GBD all-cause DALY-to-YLL ratio for children under 5, that is by 1 +YLD*/*YLL, where YLD is years lived with disability. This ratio is the factor by which non-fatal burden adds to the fatal burden of the same causes in the same age group. The ratio was taken for the under-5, all-cause stratum to match the deaths this analysis averts, and applied year by year to reflect changes over time.

The population at risk is the census-adjusted district population described in S14, by commune, year and age band, for 2014 to 2023. We excluded the 70+ band, consistent with our main dataset, which removed approximately 1·2% of the district population in 2014.

Cost-effectiveness ratios are reported only for children under 5, the only age group with evidence of a mortality benefit; the costs are those of the intervention across all age groups.

## Results

The main estimate was US$790 (95% CrI 440 to 2015) per under-5 year of life lost averted (figure S7). The general ledger gave a lower estimate of US$589 (328 to 1502), 25·4% below the main estimate, mainly because the ledger classification counts fewer shared costs as HSS delivery than the statement of functional expenses does; for example, the ledger estimate excludes the benefits of expatriate and international staff and the administration of the US office, and contains half of the costs of finance, human resources, information technology and general services. Across the two estimates, the cost per YLL averted ranged from US$589 to US$790, whereas within each estimate, the upper limit of the 95% credible interval was 4·6 times the lower limit. Thus, uncertainty about the number of deaths averted, rather than the choice of costs, dominates the uncertainty in cost-effectiveness.

**Fig. S7.**
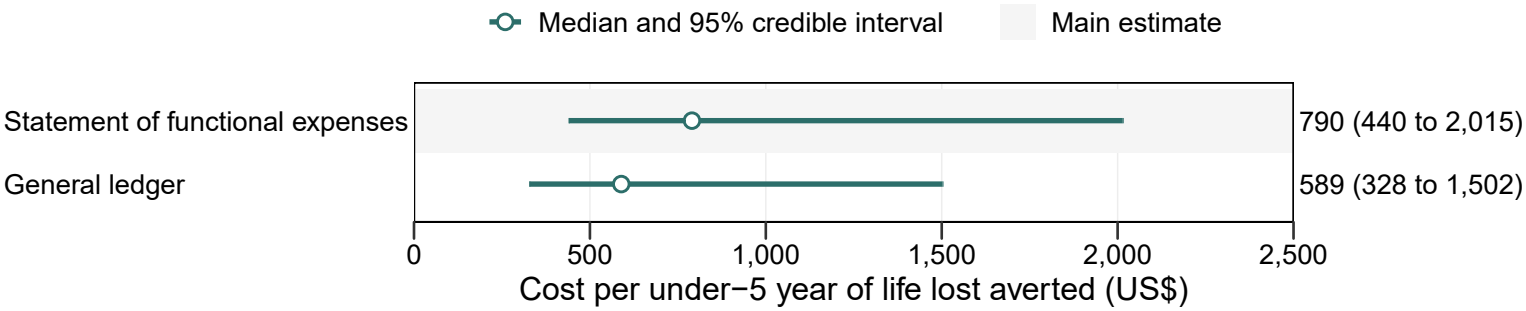
Cost per under-5 year of life lost averted under alternative cost estimates. Points show the posterior median and bars the 95% credible interval of the incremental cost per discounted year of life lost (YLL) averted among children under 5, with the values on the right; the shaded row is the main estimate. Costs are Pivot’s expenses from 2014 to 2023, pro-rated to the follow-up period and discounted at 3% to 2014. Costs are fixed within an estimate, so each interval reflects uncertainty in deaths averted, not in costs. The main estimate counts the Madagascar Healthcare Services column of Pivot’s statements of functional expenses (table S7); the ledger estimate counts each category of Pivot’s general ledger at the share shown in table S8.

**Table S8.** Expenses in Pivot’s general ledger by broad category and calendar year, 2014–2023 (US$) Expenses recorded in Pivot’s general ledger by calendar year, in nominal US dollars, grouped into broad categories. The categories excluded from HSS delivery are combined in one row and listed individually in the text. Share counted is the share of each category counted in the ledger estimate of HSS delivery costs. A dash indicates that no expense was recorded. US$ = United States dollars.

|  |  | **Calendar year** |  |  |  |  |  |  |  |  |  |  |
| **Category** | **Share counted** | **2014** | **2015** | **2016** | **2017** | **2018** | **2019** | **2020** | **2021** | **2022** | **2023** | **Total** |
|---|---|---|---|---|---|---|---|---|---|---|---|---|
| **Included in HSS delivery** |  |  |  |  |  |  |  |  |  |  |  |  |
| Direct programme costs | 100% | 484 720 | 1 148 251 | 1 728 486 | 1 202 232 | 1 450 948 | 2 737 423 | 2 126 458 | 3 256 033 | 3 287 819 | 3 515 973 | 20 938 343 |
| Programme operations | 100% | – | – | 56 638 | 450 074 | 417 258 | 491 462 | 383 071 | 771 264 | 843 027 | 647 978 | 4 060 772 |
| Monitoring, evaluation and information systems | 100% | – | – | – | 86 206 | 120 354 | 177 573 | 169 431 | 235 133 | 155 911 | 196 609 | 1 141 217 |
| Programme leadership and management, including expatriate staff | 100% | – | – | −19 231 | 115 838 | 102 118 | 31 668 | 253 161 | 32 176 | 68 825 | 122 671 | 707 226 |
| Finance, human resources, information technology and general services | 50% | 62 759 | 114 055 | 26 697 | 274 241 | 250 305 | 344 060 | 301 235 | 138 746 | 347 879 | 678 096 | 2 538 073 |
| *Subtotal* |  | *547 479* | *1 262 306* | *1 792 590* | *2 128 591* | *2 340 983* | *3 782 186* | *3 233 356* | *4 433 352* | *4 703 461* | *5 161 327* | *29 385 631* |
| **Excluded from HSS delivery** |  |  |  |  |  |  |  |  |  |  |  |  |
| Research, fundraising, governance, US office administration and other expenses | 0% | 998 596 | 876 239 | 1 975 152 | 1 552 948 | 1 778 411 | 2 274 832 | 1 653 081 | 1 855 939 | 1 949 578 | 2 441 223 | 17 355 999 |
| All ledger expenses |  | 1 546 075 | 2 138 545 | 3 767 742 | 3 681 539 | 4 119 394 | 6 057 018 | 4 886 437 | 6 289 291 | 6 653 039 | 7 602 550 | 46 741 630 |
| Counted in HSS delivery |  | 516 100 | 1 205 279 | 1 779 242 | 1 991 471 | 2 215 831 | 3 610 156 | 3 082 739 | 4 363 979 | 4 529 522 | 4 822 279 | 28 116 595 |

